# Quantifying placebo response on the MADRS scale in MDD monotherapy trials

**DOI:** 10.64898/2026.12.18.26370919

**Authors:** Christopher Wilks, Kevin M. Anderson, Karin C. Knudson, Nicholas J. Brandon, Tien Dam, Robert A. Lenz, Andrew E. Jaffe

## Abstract

When major depressive disorder (MDD) monotherapy trials fail to separate active treatment from placebo, elevated placebo response may be an important contributor. Prior characterizations of placebo response are limited by a focus on response rates rather than numerical changes in endpoints, frequent failure to distinguish monotherapy from adjunctive designs, and reliance on the Hamilton Depression Rating Scale (HAMD-17), even though the Montgomery-Asberg Depression Rating Scale (MADRS) has become the more prevalent endpoint in MDD trials. We therefore used a combination of summary data from a large published meta-analysis (Cipriani et al) for MDD trials through 2015 and publicly available data from the ClinicalTrials.gov database for trials from 2015 to 2024 to quantify numerical placebo response on MADRS in monotherapy trials. Across 42 monotherapy MDD trials with a placebo arm, the mean change from baseline in the placebo arm was −11.9 units on MADRS (SD = 2.6). We then developed an approach for converting between HAMD-17 and MADRS efficacy results using 13 studies that measured both scales; applying this conversion to the average HAMD-17 placebo change reported by Stone et al (−8.02) produced a MADRS-equivalent change of −11.8, closely matching our directly observed mean. We lastly characterized this placebo response across study-level characteristics. We found no evidence that placebo response has increased over time, but did find that a larger placebo response was associated with larger trial size, and with more (drug) arms. Together, these benchmarks can help inform trial design, and allow investigators to contextualize results from placebo-controlled MDD monotherapy trials.

## Introduction

Major depressive disorder (MDD) is a major public health burden worldwide, and features high heterogeneity in clinical symptomatology (1), neurobiological underpinnings (2), and subsequent treatment response. Only half of MDD patients respond to first line SSRI treatment, and those non-responding patients often try several additional treatments to achieve remission (3,4), as evaluated through large and complex clinical trials like STAR-D (5). Furthermore, these treatments produce extensive side effects related to weight gain, sexual dysfunction, and sleep disturbances (6). While new therapies under development have the potential to offer improvements in depressive symptoms with more tolerable side effect profiles, separating active treatments from placebo, particularly in a monotherapy design, has been challenging.

Placebo-controlled trials are the gold standard for establishing antidepressant efficacy, yet failure to separate from placebo is common in MDD, including for medications that have previously demonstrated statistically significant superiority over placebo. High placebo response has also been associated with smaller placebo-adjusted treatment effect sizes (4,7). Determining whether a drug failed to separate from placebo because it was ineffective, or because a large placebo response obscured a real drug effect, is therefore critical. Recent negative trials (e.g. those that fail to reach statistical significance on primary and/or secondary endpoints related to depressive symptoms) often describe “high” placebo response as the culprit in press releases or scientific publications (8,9). Characterizations of historical placebo response could better contextualize these trial results and better classify whether trials failed due to increased placebo response (i.e. more improvement in placebo arm) versus insufficient drug response (i.e. less improvement in the drug arm(s)).

This paper addresses several existing gaps. First, previous efforts have focused on binary response outcomes, consisting of the percentage of patients that showed clinical response (defined as 50% reduction in scores on a scale to measure depression) rather than numerical changes in clinical trial endpoints. Second, many past efforts have combined monotherapy and adjunctive trials which may have differences in placebo response. Third, there has been a large shift from using the Hamilton Depression Rating Scale (HAMD), typically with 17 items (HAMD-17) (10), to the Montgomery-Asberg Depression Rating Scale (MADRS) (11) as the primary endpoint of trials. Many previous characterizations of placebo response focused specifically on HAMD-17, whereas contemporary trials more commonly use MADRS (12). Our goal here was therefore to quantify placebo response on the MADRS scale in MDD monotherapy trials, refine the ability to translate between the HAMD-17 and MADRS scales, and identify correlates of placebo response in these monotherapy trials.

Stone et al (12) produced the most complete characterization of placebo response in MDD monotherapy trials via “mega-analysis”. Researchers at the Food and Drug Administration (FDA) re-analyzed sponsor-provided patient-level data across 232 randomized, double blind, placebo-controlled trials across 73,388 adult and child participants of drug monotherapy for major depressive disorder submitted by drug developers to the FDA between 1979 and 2016, which included 24,711 patients on placebo (33.8%). As the 17 item HAMD scale (HAMD-17) was the most prevalent endpoint in these trials, all other scales – including MADRS (23.1% of trials) but also other versions of HAMD with differing numbers of items – were converted at the patient level to HAMD-17 equivalents using quadratic equations. The mean change from baseline in the placebo arm of MDD monotherapy trials in adult patients was 8.02 (within study SD = 7.18, overall SD = 7.39) units on the HAMD-17 scale. However, the corresponding effect size on the MADRS scale cannot be estimated from these summary statistics, as their conversion equations involve cubic terms and cannot be applied to the differences in HAMD-17 reported in the paper. Neither study- nor subject-level data was available from this publication, given the data sources being sponsor-submitted datasets.

Another large-scale recent effort to characterize drug response was performed by Cipriani et al (13) which focused on differential efficacy of various antidepressants. This meta-analysis involved summary statistics from 522 trials comprising 116,477 participants through 2015. While this effort did not focus specifically on quantifying placebo response, the authors made the summary data from each trial arm, including the publication year, sample size, assessment (MADRS versus HAMD), baseline severity, and change from baseline available as a supplementary data file.

Here, we used a combination of summary data from Cipriani et al for trials through 2015 and then publicly available data from the Clinicaltrials.gov database for trials from 2015 to 2024 to quantify placebo response on MADRS in MDD monotherapy trials. We then developed an approach for converting between HAMD-17 and MADRS efficacy results using results from 13 studies that measured both MADRS and HAMD-17. We lastly characterized this placebo response over time and across various study-level characteristics. Together, we present a resource for contextualizing results from placebo-controlled MDD monotherapy trials.

## Results

### Placebo response on MADRS in MDD monotherapy trials

We identified 42 MDD studies that had a placebo arm and used the MADRS assessment as an endpoint by combining extracted data from Cipriani et al (13) (n=26 studies) and from Clinicaltrials.gov (n=16 studies) between 1984 and 2024 (Tables S1-S4). Only 10.5% of total studies reported in Cipriani et al used the MADRS assessment, compared to 45% that used the HAMD-17 scale and 30.5% that used the older HAMD-21 scale. In total, these 42 studies comprised 5,934 patients randomized to placebo. Across these 42 studies with MADRS, the mean change from baseline (CfB) in the placebo arm was −11.9 (Figure 1) with standard deviation (SD) of 2.6, and a median of −12.2 (with interquartile range, IQR = −10.8 to −13.8). This median was identical to a sample size-weighted mean (by weighting the number of patients randomized to each study’s placebo arm) calculated as −12.2.

**Figure 1:**
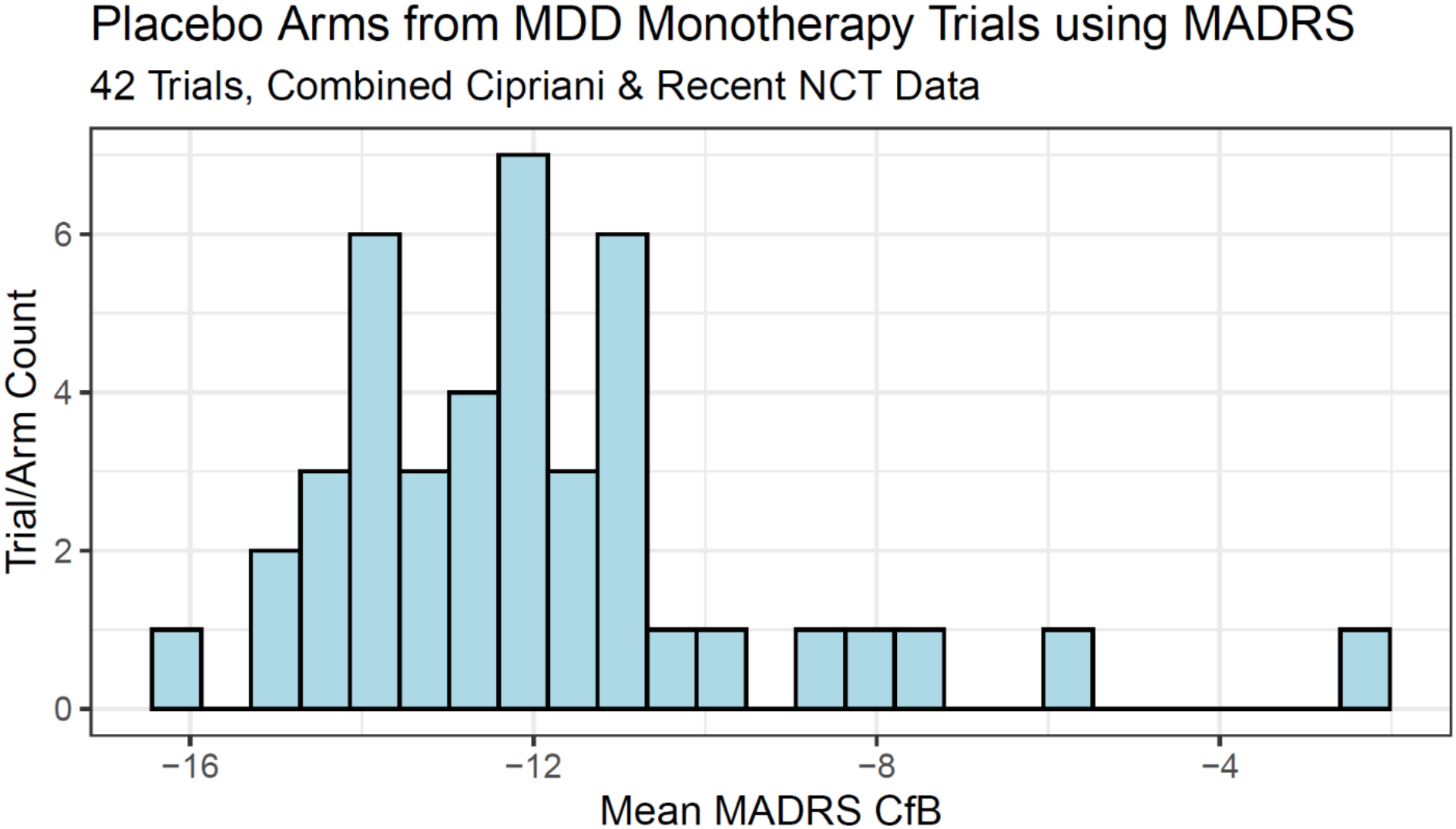
Histogram showing the distribution of change-from-baseline values observed on the MADRS total score endpoint across 42 trials.

### Converting between changes on HAMD-17 and MADRS endpoints

To leverage the larger collection of HAMD-17 trials when associating study-level characteristics with placebo response, we needed to convert HAMD-17 effects to MADRS effects. Cipriani et al inconsistently reported efficacy across treatment arms – while all studies provided baseline severity (mean MADRS or HAMD-17) some studies provided changes-from-baseline (CfB) estimates (using negative values, 66 studies) while others provided the resulting scores after treatment (using positive values, 39 studies). We converted the CfB values to mean follow-up values via addition (CfB+Base), and then inverted the formula provided by Stone et al (12) in its supplement [HAMD-17 = 1.92 + 0.709^*^MADRS −2.57e-5^*^MADRS^3^] to convert both baseline and follow-up HAMD-17 scores to MADRS equivalents and then computed their difference for each study. This produced placebo response data on the MADRS scale from observed (n=26) and HAMD-17-converted (n=105) studies from Cipriani et al.

Because the relationship between the two scales is nonlinear (the conversion equation includes a cubic term), CfB scores cannot be converted directly with this equation. Instead, baseline and endpoint total scores must each be converted from HAMD-17 to MADRS and the MADRS CfB computed from the converted values, which is not possible when only CfB is reported. We therefore identified 38 treatment arms across 13 clinical trials that had efficacy results posted on ClinicalTrials.gov on both MADRS and HAMD-17 (Table S5) and fit a linear model to convert between efficacy/CfB results on MADRS changes as a function of HAMD-17 changes. Using data from all arms, the following equation converted from HAMD-17 to MADRS: ΔMADRS = 0.75^*^ΔHAMD17 – 5.81 (Figure 2A). Applying this equation to the average placebo change in adult patients reported in Stone et al (CfB=-8.02) produced a MADRS-converted CfB of −11.8, which was remarkably similar to the overall mean of −11.9 across 42 studies shown in Figure 1.

**Figure 2:**
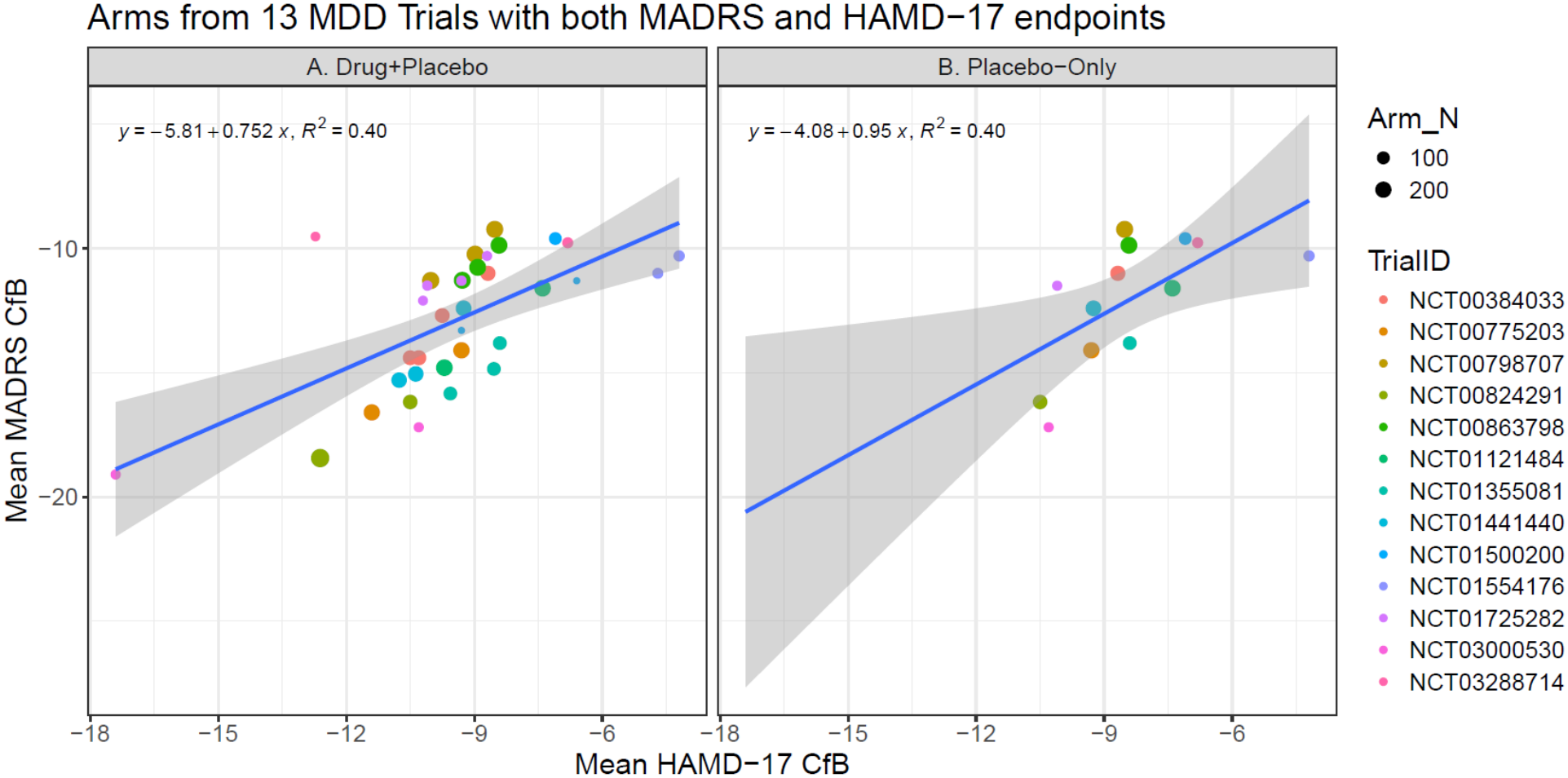
Converting between MADRS and HAMD-17 Total scores using linear regression using (A) all trial arms, both active and placebo, versus (B) placebo trial arms only. Point size is proportional to sample size and trial arms are colored by NCT trial identifier.

As a sensitivity analysis, we performed the same analyses using only CfB values for placebo arms from these 13 trials, and obtained a comparable equation for performing this conversion: ΔMADRS = 0.95^*^ΔHAMD17 −4.1. This produced a comparable −11.7 when converting the overall −8.02 HAMD-17 placebo mean change from Stone et al. We note these placebo responses are larger than prior research on converting between HAMD-17 and MADRS would suggest, as a recent paper reported −8 on HAMD-17 converts to −9 on MADRS (14)(14)

### Correlates of MADRS placebo response

We next combined the 147 placebo arms across Cipriani et al (n=131) and ClinicalTrials.gov (n=16), spanning 145 trials, and used random-effects meta-regression to test for factors that predict placebo response at a trial level. This approach weights each arm by the precision of its estimated change and estimates between-trial heterogeneity (τ^2^) explicitly to model associations between trial-level characteristics and CfB on MADRS (Figure 3; see *Methods*). Placebo response was highly heterogeneous across trials (pooled mean CfB=-12.9 MADRS units, 95% CI −13.4 to −12.4; between-trial SD [τ] = 2.9; I^2^ = 90%). In contrast to reports that placebo response has increased over time (9), we found no such trend across the full set of studies (+0.03 units/year, 95% CI −0.03 to 0.09, p = 0.37, Figure 3B), though among the 42 arms originally measured on MADRS there was a weak trend toward more modest placebo response in more recent studies (+0.10 units/year, 95% CI 0.00 to 0.20, p = 0.050) that did not persist once HAMD-17-converted arms were included.

**Figure 3:**
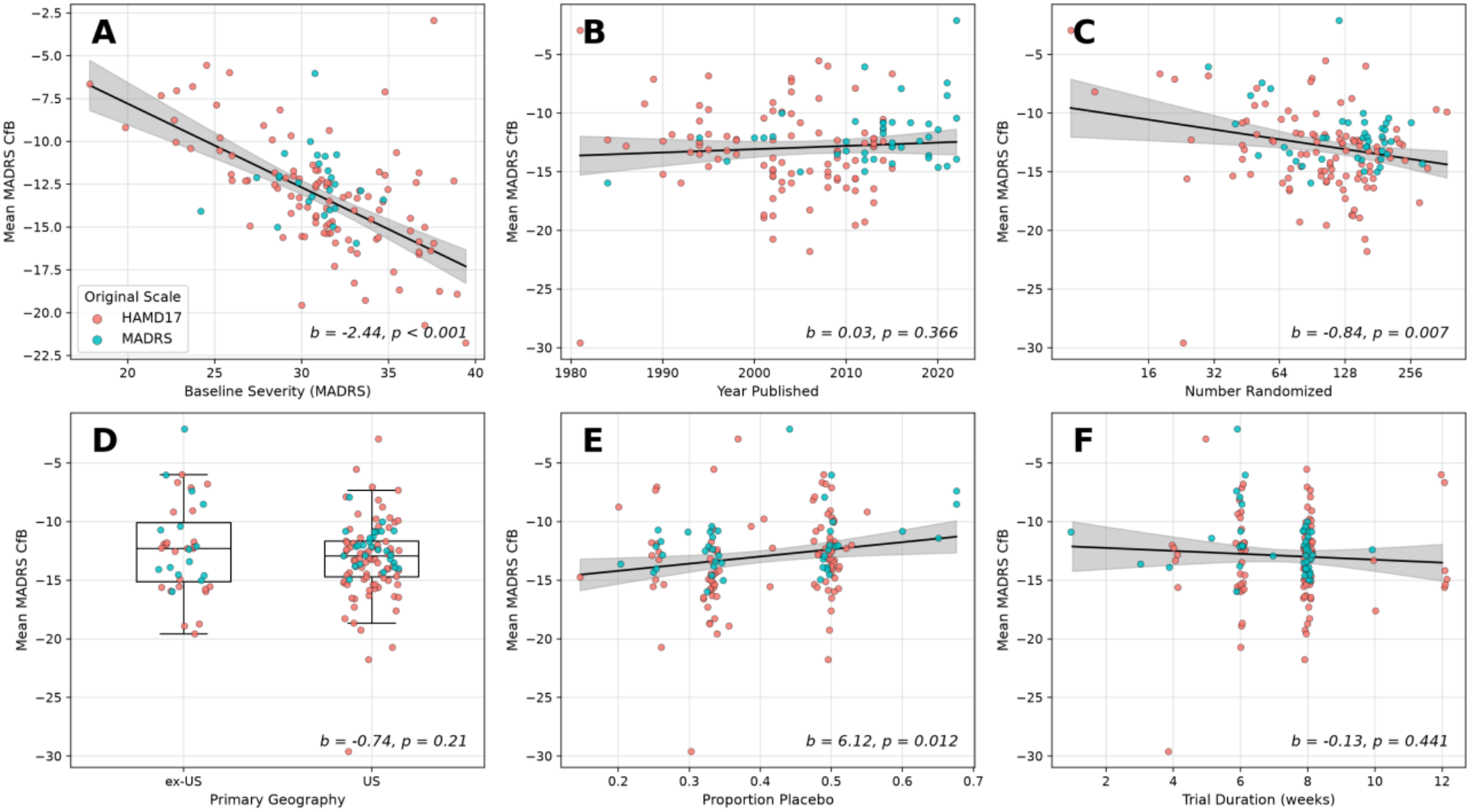
Clinical correlates of MADRS change-from-baseline values in the placebo arms of monotherapy RCTs, including (A) baseline severity on the MADRS scale (baselines of HAMD-17 arms converted), (B) publication year, (C) total number randomized (log2 scale), (D) primary geography, (E) the proportion of participants randomized to placebo, and (F) trial duration in weeks. Lines and shaded bands (A, B, C, E, F) show random-effects meta-regression fits with 95% confidence intervals; b and p values are the corresponding meta-regression coefficients and Knapp-Hartung-adjusted p-values for each moderator alone (see Methods; Table S6 reports the full sensitivity analysis). Points are colored by whether that trial arm was originally measured using MADRS or converted to MADRS-equivalent units from HAMD-17. Baseline severity is available only for arms from Cipriani et al (one arm with a baseline above the MADRS maximum is omitted from A); b is the change in mean CfB per 5 MADRS points (A), per year (B), per doubling of arm size (C), for US versus ex-US (D), across the full 0 to 1 range of the proportion randomized to placebo (E), and per week (F). Publication status was not associated with placebo response and is not plotted (see text).

Larger placebo arms, defined by the number of participants randomized to placebo (modeled on a log_2_ scale), showed larger improvements (−0.84 MADRS units per doubling of arm size, 95% CI −1.44 to −0.24, p = 0.007; −0.97 after adjusting for original scale, p = 0.002, Figure 3C), regardless of whether MADRS or HAMD-17 was the original endpoint. We found no effect of study geography, specifically whether studies were predominantly conducted in the United States (US) versus outside of the US (ex-US: −0.74 units, 95% CI −1.89 to 0.42, p = 0.21, Figure 3D). We also found that a higher proportion of participants randomized to placebo (i.e., fewer active drug arms) was associated with a smaller placebo response (+0.61 units per 10-percentage-point increase, 95% CI 0.14 to 1.09, p = 0.012; +0.61 after adjusting for scale, 95% CI 0.14 to 1.07, p = 0.010, Figure 3E), likely relating to expectation biases of study participants (15), and present regardless of original scale. We additionally examined trial duration, which was not associated with placebo response (−0.13 units/week, 95% CI −0.45 to 0.20, p = 0.44, Figure 3F), although 86% of trials lasted 6 or 8 weeks, limiting our ability to detect a duration effect. In a model including all five factors and original scale (138 arms with complete data), trial size (p = 0.002) and proportion randomized to placebo (p = 0.021) remained associated with placebo response, whereas year, geography and duration did not (all p > 0.4); together these factors explained 11% of the between-trial variance (residual I^2^ = 89%).

We next examined two additional factors that were available only for the Cipriani arms. Baseline severity (130 arms; one arm with an implausible baseline was excluded) was the strongest correlate of placebo response: arms with higher baseline MADRS (or MADRS-equivalent) severity showed larger improvement (−2.44 units per 5-point higher baseline, 95% CI −2.98 to −1.91, p < 0.001, Figure 3A), and this single factor explained about half of the between-trial variance (R^2^ = 49%). Placebo response did not differ between published trials and unpublished regulatory or sponsor reports (131 arms, 21 unpublished; unpublished vs published: −0.54 units, 95% CI −1.97 to 0.90, p = 0.46). Because baseline severity is a plausible confounder of the other associations, we refit each factor on the same arms with and without baseline severity (Table S7). Adjusting for baseline severity roughly halved residual between-trial variance (τ^2^ from 6.9-7.6 to 3.6-4.0), attenuated the association with arm size (−0.99 to −0.52 units per doubling, p = 0.002 to 0.048), left the proportion randomized to placebo borderline (p = 0.062 to 0.057; it was already weaker in the Cipriani arms alone than in all 147 arms), and revealed a nominal association with trial duration (−0.30 units per week, 95% CI −0.58 to −0.02, p = 0.036), indicating larger improvement in longer trials, an association that was masked before adjustment because longer trials enrolled slightly less severe patients (r = −0.26); year, geography and publication status remained unassociated. In a joint model of arm size, proportion placebo, geography, duration, baseline severity, publication status and original scale (129 arms; year was omitted because it is missing for 8 unpublished trials), baseline severity remained strongly associated (−2.58 units per 5 points, 95% CI −3.14 to −2.03, p < 0.001) and the model explained 53% of the between-trial variance (residual I^2^ = 78%), whereas arm size (p = 0.075), proportion placebo (p = 0.10) and duration (p = 0.072) were no longer clearly associated and geography became nominally associated (US vs ex-US: +1.13 units, 95% CI 0.18 to 2.09, p = 0.020). These adjusted results are exploratory, because baseline severity was not available for the ClinicalTrials.gov arms and several associations were examined.

These findings were consistent using ordinary least-squares (OLS) linear regression that weights every arm equally (Figure S1) – the approach used in earlier characterizations of placebo response and in our original analysis (see *Methods*). After adjusting for original scale, OLS gave similar associations for trial size (b = −0.95, p = 0.001), proportion randomized to placebo (b = 7.47, p = 0.005), year (b = 0.01, p = 0.86), geography (b = −0.71, p = 0.27), baseline severity (b = −2.19 per 5 points, p < 0.001) and publication status (b = −0.58, p = 0.48), and OLS restricted to the 42 MADRS-only arms reproduced the weak year trend seen in the meta-regression (R = 0.31, p = 0.045). The meta-regression results were also robust to using the DerSimonian-Laird heterogeneity estimator, Wald rather than Knapp-Hartung tests, cluster-robust standard errors by trial, exclusion of arms with imputed variances, and alternative assumptions used to derive arm-level variances (Table S6). The association with baseline severity was likewise unchanged in every scenario (all p < 0.001) except the subset of 26 MADRS-measured Cipriani arms, whose baselines span only 24 to 35 (−0.14 units per 5 points, p = 0.88), and publication status was unassociated in every scenario (all p > 0.4). The only scenario that materially changed our conclusions was one that ignored between-trial heterogeneity entirely (τ^2^ = 0), which is not appropriate given I^2^ = 90%: this attenuated the association with trial size (p = 0.32) and produced nominally significant unadjusted associations for year, geography and duration.

## Discussion

In this study, we quantified numerical placebo response on the MADRS scale across 42 MDD monotherapy trials and estimated a mean change from baseline of −11.9 units (SD = 2.6) in the placebo arm. This estimate provides an empirical benchmark for interpreting individual trials across both placebo and drug arms. In the placebo arm, characterizations of “large” placebo response should be reserved for effect estimates exceeding 14.5 (>1 SD) or 17.1 (>2 SD) units of improvement on MADRS. In the drug arm, MADRS improvements must substantially exceed 12 points of improvement to separate from our estimated historical placebo response. These estimates provide useful priors for designing well-powered MDD monotherapy trials.

Our findings both extend and qualify prior characterizations of placebo response with particular focus on monotherapy trials. In contrast to earlier reports that placebo response (regardless of monotherapy or adjunctive design) has increased over time (9), we observed no such temporal trend in this larger and more recent set of monotherapy studies. If anything, monotherapy trials using MADRS showed more modest placebo response in more recent years. We did identify other associations with aspects of study design, including larger placebo response in larger trials and in trials with multiple active drug arms (i.e. a lower probability of placebo assignment), consistent with a role for patient expectation (15). We estimated these associations using random-effects meta-regression, which accounts for between-trial heterogeneity in placebo response, and results were consistent using standard (unweighted) linear regression. We found no association between trial duration and placebo response, although most trials lasted 6 or 8 weeks and duration therefore varied little. A modest association with longer duration emerged only after adjusting for baseline severity (larger improvement in longer trials), which we regard as exploratory. Baseline severity was the strongest correlate of placebo response, with arms of more severely depressed patients showing larger improvements and about half of the between-trial variance explained, as expected since patients with more severe symptoms have more room to improve. Adjusting for baseline severity attenuated the associations with trial size and the proportion randomized to placebo, so these design-related associations may partly reflect differences in baseline severity, which we could assess only for the Cipriani arms. Placebo response did not differ between published and unpublished trials. Notably, the placebo responses implied by our HAMD-17-to-MADRS conversion were more pronounced than prior crosswalk estimates would predict, as Leucht et al (14) reported that a −8 change on HAMD-17 corresponds to approximately −9 on MADRS, whereas our equations map the same change to roughly −11.7 to −11.8. This discrepancy could reflect using data from a single development program (mirtazapine) by a single sponsor (Organon) across a large number of studies, rather than few studies per sponsor across a larger number of studies/sponsors.

Several limitations should be considered when interpreting these results. Our analyses relied on trial- and arm-level summary statistics rather than patient-level data, which precluded us from modeling within-trial heterogeneity or applying the nonlinear (cubic) patient-level conversion from Stone et al directly to change scores. Our MADRS estimates were also drawn from a combination of published summary data (13) and ClinicalTrials.gov postings, which differ in completeness and reporting conventions, and the number of trials reporting both scales was modest (13 trials, 38 arms). Because random-effects meta-regression was our primary analytic approach for these associations, arm-level variances had to be reconstructed from reported standard deviations and standard errors under assumptions we varied in sensitivity analyses, and the moderators we examined explained only a modest share of the substantial between-trial heterogeneity in placebo response (R^2^ = 11%, residual I^2^ = 89%); adding baseline severity raised R^2^ to 53% (residual I^2^ = 78%) in the Cipriani arms. We also did not examine other trial attributes that may influence placebo response, such as number of study sites. Baseline severity and publication status could be examined only for the Cipriani arms, because they are not recorded in the ClinicalTrials.gov data we extracted. Finally, we restricted our analysis to monotherapy trials, and placebo response in adjunctive designs may differ. Despite these limitations, we provide an updated MADRS-specific benchmark for placebo response in MDD monotherapy trials alongside a practical means of translating between the two most common depression rating scales. Together, these tools should help investigators and sponsors contextualize new trial results and distinguish genuinely elevated placebo response from low drug efficacy.

## Methods

### Reporting guidelines

This study is a secondary analysis of trial-level summary data drawn from an existing systematic review and network meta-analysis (13) and from ClinicalTrials.gov, rather than a new systematic review. We did not perform a new literature search, register a protocol, or assess risk of bias, but we report the study following the PRISMA 2020 statement (16) for the items that apply to this design: data sources and dates of retrieval, eligibility criteria, data extraction, and synthesis methods are described below.

### Processing Cipriani data

We started with the supplementary dataset of Cipriani et al (13), specifically the “Cipriani et al_GRISELDA_Lancet 2018_Open data.xlsx” file, and filtered to studies that contained a placebo arm. We also extracted the location/country from each trial in the supplementary material using fuzzy matching and merged into this Open data file. We lastly cleaned up study names and years of publication. See ‘cipriani_data_cleaning.R’ in our supplementary materials.

### Obtaining and processing ClinicalTrials.gov data

Clinical trial information was downloaded initially from ClinicalTrials.gov in bulk (XML) on December 13th 2024. From these data, 2022 was the most recent completion year among eligible trials with posted MADRS results. These data were then processed to extract ID and condition (indications/diseases) fields from the XML files into tab-delimited (TSV) based record files, one-line/row per trial, keyed by the ClinicalTrials.gov ID (NCTID). The extracted condition field was sorted and filtered by keyword. This process started by filtering for those conditions which had the keyword “major” and then “disorder”. From this subset of conditions, we removed those conditions which *did not* have the partial keyword ““depres” in them to reduce a large number of false positives which were not major depressive disorder specifically. This set of filtered conditions was then used to extract all trials which had those conditions from the total set. We used this method as the bulk download and parsing pipeline already existed for other purposes (internal ClinicalTrials.gov data browser).

For each trial identified using the method described above, we retrieved the current full trial record from ClinicalTrials.gov in JSON format. The formatting used the structured nature of the JSON trial record format to extract fields of interest, such as: trial type (intervention or not), trial design (including measures used, such as MADRS and/or HAMD^*^, as well as primary and secondary outcomes), trial arms, baseline measurements, and outcome measurements if available. Additional filtering was done during this stage, including manual curation, to ensure a set of trials that had outcome data reported, among other requirements. Specifically, we prioritized filtering for those trials which had 1) results and 2) used either (or both) MADRS and HAMD^*^ measures.

We retained studies with a placebo arm and computed the fraction of study participants assigned to placebo for each study. We also converted positive least square mean differences (LSMDs) to negative values for consistency across studies. Lastly, we used the ClinicalTrials.gov listing to manually enter the study duration since this was not consistently reported in the automated data dumps. See ‘ctgov_data_cleaning.R’ in our supplementary materials.

### Estimating placebo changes

We combined placebo arm summary data from the trials across Cipriani and ClinicalTrials.gov data sources, and retained the study ID, year completed, change from baseline on MADRS, and number randomized. We computed summary statistics including the total number randomized, mean and median changes from baseline across studies, the standard deviation of the mean changes from baseline, and sample size-weighted mean changes from baseline. See ‘madrs_placebo_distribution.R’ in our supplementary materials. These change-from-baseline values were not normalized for trial duration; most trials lasted 6 or 8 weeks, and duration was not associated with placebo response in univariate analyses (see Results).

### Converting between endpoints

We selected trials from ClinicalTrials.gov that were interventional, and retained trial arms with at least 100 patients at baseline, resulting in 43 arms across 14 trials. One trial was a relapse prevention study upon manual review (NCT00596817) and its two arms (placebo, Vortioxetine) were removed. Another trial (NCT01500200) featured a non-response phase with results across three arms (placebo, ALKS_5461_2mg, ALKS_5461_8mg) reported on ClinicalTrials.gov. After removing these five arms across two trials, there were 38 arms across 13 clinical trials (see Table S5). We first fit a univariate linear regression model of change from baseline on MADRS versus HAMD-17 using the ‘lm’ function in R across all 38 trial arms, and then as sensitivity analysis, fit the same model using the 13 trial arms corresponding to placebo treatment. See ‘madrs_hamd_conversion.R’ in our supplementary materials.

### Correlates of placebo response

We combined the trial arms that measured change from baseline on MADRS with values obtained by converting from HAMD-17 to MADRS-equivalent changes across ClinicalTrials.gov (n=16 placebo arms) and Cipriani (n=131 placebo arms) data sources, yielding 147 placebo arms from 145 trials (two trials contributed two placebo arms each). We modeled associations between trial-level characteristics and change from baseline on MADRS using random-effects meta-regression, implemented in custom Python code using NumPy and SciPy (‘placebo_metaregression.py’ in our supplementary materials), which weights each arm by the inverse of its within-arm sampling variance plus a between-trial variance (τ^2^) estimated by restricted maximum likelihood (REML), with Knapp-Hartung-adjusted tests. Arm-level variances are not part of the cleaned data files and were reconstructed as follows. For Cipriani arms, we used the reported standard deviation divided by the square root of the number randomized. For the 43 arms that reported endpoint scores rather than change scores, we converted the endpoint standard deviation to a change-score standard deviation assuming equal baseline and endpoint standard deviations and a baseline-endpoint correlation of 0.5. For HAMD-17 arms, we rescaled the resulting standard deviation to MADRS units using the local slope of the Stone et al conversion function (delta method). For ClinicalTrials.gov arms, we used the reported standard error or, where only a standard deviation was available, the standard deviation divided by the square root of the sample size; two arms with neither were assigned the median standard deviation of arms measured on MADRS. Moderators were publication year (Cipriani et al) or completion year (ClinicalTrials.gov; unavailable for 8 unpublished trials), log2 number randomized to placebo, proportion randomized to placebo, US versus ex-US, and trial duration in weeks (available for 146 of 147 arms; taken from Cipriani et al or manually entered from ClinicalTrials.gov, see above). For Cipriani arms we additionally examined baseline severity (the baseline mean on the MADRS scale, with HAMD-17 baselines converted using the Stone et al equation, centered at 30 and scaled per 5 points; one arm with a baseline above the MADRS maximum of 60, Shipley1981, was treated as missing) and publication status (unpublished trials, i.e. regulatory or sponsor reports, versus published trials, as labeled in the Cipriani et al data; 21 of 131 arms). Neither is recorded for the ClinicalTrials.gov arms, which were therefore not included in models using them. Each moderator was examined alone, adjusted for original scale, and interacted with original scale; all moderators were also examined jointly. Because year is missing for 8 unpublished trials, a second joint model that added baseline severity and publication status omitted year. To separate the effect of adjusting for baseline severity from the effect of excluding the ClinicalTrials.gov arms, we also fit each moderator with and without baseline severity on exactly the same arms. Models were fit to complete cases.

As a sensitivity analysis, we repeated these associations using ordinary least-squares linear regression that weights every arm equally, the approach used in our initial analysis and in earlier characterizations of placebo response (‘placebo_associations.R’ in our supplementary materials): we first performed univariate linear regression, and then fit multiple regression models including the study design factor, original measurement scale (MADRS or HAMD-17), and their statistical interaction. We also refit the meta-regression models using the DerSimonian-Laird heterogeneity estimator, Wald z tests, cluster-robust standard errors by trial, baseline-endpoint correlations of 0.3 and 0.7 for arms with endpoint-only variances, exclusion of arms with imputed variances, restriction to arms originally measured on MADRS, and no between-trial variance (τ^2^ = 0); we additionally assessed the influence of individual arms via leave-one-out analysis. Our meta-regression implementation reproduced results from the metafor R package (REML, DerSimonian-Laird and cluster-robust variants) to within 1e-6 (‘validate_metaregression.R’ in our supplementary materials).

## Acknowledgements

Claude (Anthropic), a generative AI tool, was used to assist with editing the manuscript text and preparing submission materials. The authors reviewed and edited all AI-assisted content and take full responsibility for the content of this manuscript.

## Data availability

All data analyzed in this study are publicly available. Trial-level summary data for trials through 2015 were obtained from Cipriani et al (13), and data for later trials were obtained from ClinicalTrials.gov as described in Methods. The extracted and cleaned arm-level data used in all analyses are provided in Supplementary Tables S1-S7 (SupplementaryTables_S1-S7.xlsx), and the code to reproduce the analyses is provided as supplementary material (supplementary_code.zip).

## Ethics statement

This study used only publicly available, aggregate trial-level summary data from a published meta-analysis and from ClinicalTrials.gov. No individual participant data were accessed, so institutional review board approval and informed consent were not required.

## Supplementary Tables

Supplementary Tables S1-S7 are provided as a single Excel workbook (SupplementaryTables_S1-S7.xlsx), with one sheet per table.

**Table S1**. Trial locations for the Cipriani et al (13) trials, extracted from that paper’s supplementary material: region and primary geography (US vs. ex-US).

**Table S2**. Cleaned Cipriani et al (13) arm-level data (placebo and drug arms): publication year, number randomized, original measurement scale, baseline and change from baseline on MADRS (HAMD-17 arms converted), region, proportion randomized to placebo, and publication status.

**Table S3**. Arm-level results for the ClinicalTrials.gov trials identified as described in Methods (drug, placebo, and device arms) before cleaning: outcome measure (MADRS or HAMD), mean change from baseline with its standard error and standard deviation, number of patients, year completed, and trial links.

**Table S4**. Cleaned ClinicalTrials.gov placebo-arm data used in the analyses, adding the proportion of participants randomized to placebo and trial duration.

**Table S5**. ClinicalTrials.gov trial arms reporting change from baseline on both MADRS and HAMD-17 (43 arms across 14 trials, before the exclusions described in Methods), used to fit the conversion between scales.

**Table S6**. Sensitivity of the meta-regression associations between trial characteristics and placebo-arm MADRS change from baseline: estimates for each moderator under each sensitivity scenario (heterogeneity estimator, test, standard-error type, arm inclusion, and variance assumptions), fitted alone and adjusted for original measurement scale.

**Table S7**. Associations between trial characteristics and placebo-arm MADRS change from baseline, without and with adjustment for baseline severity, each moderator fitted on the same Cipriani et al arms.

## Supplementary Figures

**Figure S1:**
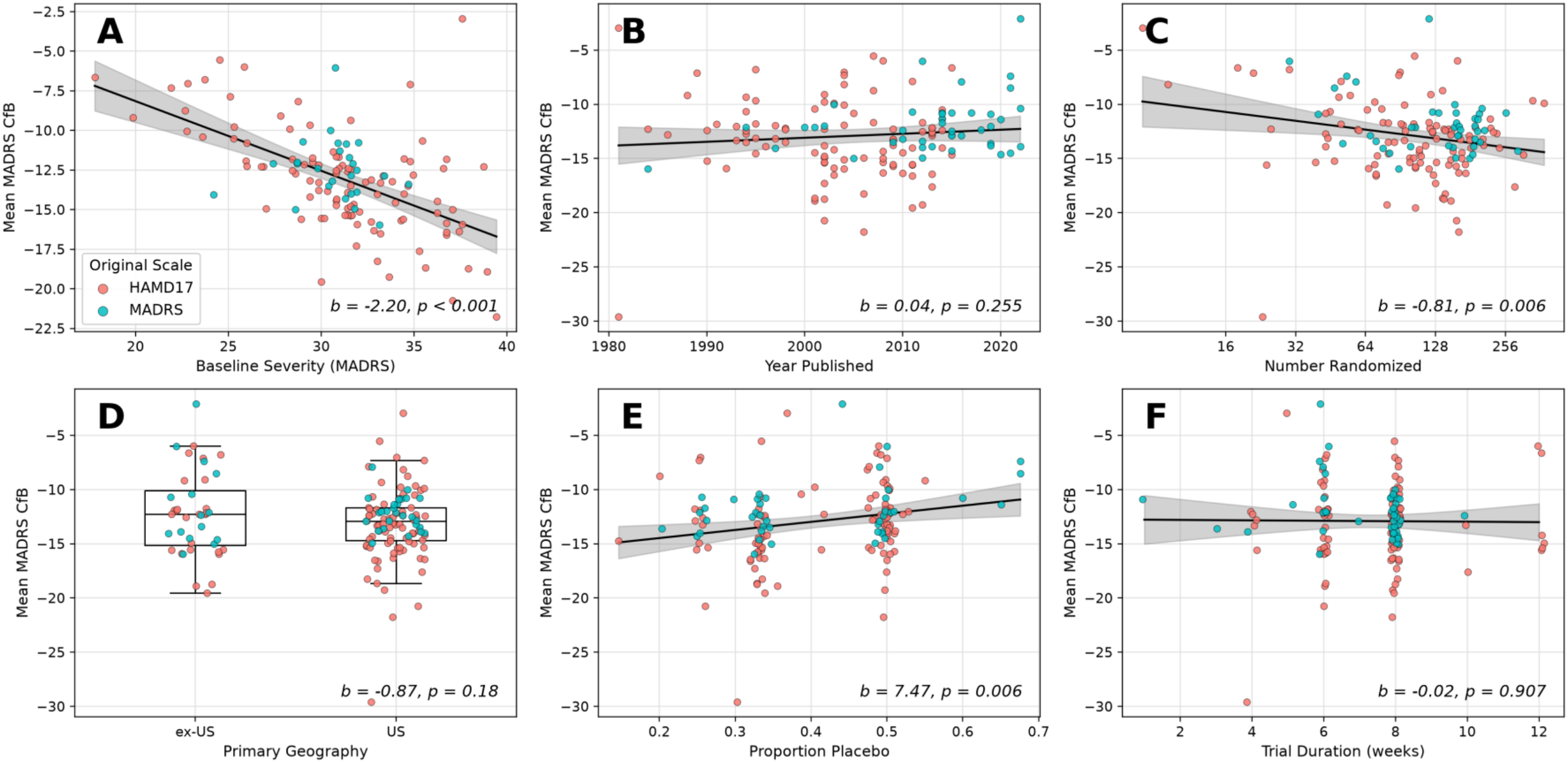
Sensitivity analysis of the clinical correlates in Figure 3 using unweighted ordinary least-squares (OLS) linear regression, which weights every placebo arm equally. Panels match Figure 3: (A) baseline severity on the MADRS scale (baselines of HAMD-17 arms converted; Cipriani et al arms only), (B) publication year, (C) total number randomized (log2 scale), (D) primary geography, (E) the proportion of participants randomized to placebo, and (F) trial duration in weeks. Lines and shaded bands (A, B, C, E, F) show OLS fits with 95% confidence intervals; b and p values are the OLS coefficients and p-values for each moderator alone, in the same units as Figure 3. Points are colored by whether that trial arm was originally measured using MADRS or converted to MADRS-equivalent units from HAMD-17.

## References

1. Fried EI, Nesse RM. Depression is not a consistent syndrome: An investigation of unique symptom patterns in the STAR*D study. J Affect Disord. 2015 Feb 1;172:96–102.

2. Drysdale AT, Grosenick L, Downar J, Dunlop K, Mansouri F, Meng Y, et al. Resting-state connectivity biomarkers define neurophysiological subtypes of depression. Nat Med. 2017 Jan;23(1):28–38.

3. Turner EH, Matthews AM, Linardatos E, Tell RA, Rosenthal R. Selective publication of antidepressant trials and its influence on apparent efficacy. N Engl J Med. 2008 Jan 17;358(3):252–60.

4. Khan A, Detke M, Khan SRF, Mallinckrodt C. Placebo response and antidepressant clinical trial outcome. J Nerv Ment Dis. 2003 Apr;191(4):211–8.

5. Rush AJ, Trivedi MH, Wisniewski SR, Nierenberg AA, Stewart JW, Warden D, et al. Acute and longer-term outcomes in depressed outpatients requiring one or several treatment steps: a STAR*D report. Am J Psychiatry. 2006 Nov;163(11):1905–17.

6. Ferguson JM. SSRI antidepressant medications: adverse effects and tolerability. Prim Care Companion J Clin Psychiatry. 2001 Feb;3(1):22–7.

7. Iovieno N, Papakostas GI. Correlation between different levels of placebo response rate and clinical trial outcome in major depressive disorder: a meta-analysis. J Clin Psychiatry. 2012 Oct;73(10):1300–6.

8. Rutherford BR, Roose SP. A model of placebo response in antidepressant clinical trials. Am J Psychiatry. 2013 Jul;170(7):723–33.

9. Walsh BT, Seidman SN, Sysko R, Gould M. Placebo response in studies of major depression: variable, substantial, and growing. JAMA. 2002 Apr 10;287(14):1840–7.

10. Hamilton M. A rating scale for depression. J Neurol Neurosurg Psychiatr. 1960 Feb;23:56–62.

11. Montgomery SA, Asberg M. A new depression scale designed to be sensitive to change. Br J Psychiatry. 1979 Apr;134:382–9.

12. Stone MB, Yaseen ZS, Miller BJ, Richardville K, Kalaria SN, Kirsch I. Response to acute monotherapy for major depressive disorder in randomized, placebo controlled trials submitted to the US Food and Drug Administration: individual participant data analysis. BMJ. 2022 Aug 2;378:e067606.

13. Cipriani A, Furukawa TA, Salanti G, Chaimani A, Atkinson LZ, Ogawa Y, et al. Comparative efficacy and acceptability of 21 antidepressant drugs for the acute treatment of adults with major depressive disorder: a systematic review and network meta-analysis. Lancet. 2018 Apr 7;391(10128):1357–66.

14. Leucht S, Fennema H, Engel RR, Kaspers-Janssen M, Szegedi A. Translating the HAM-D into the MADRS and vice versa with equipercentile linking. J Affect Disord. 2018 Jan 15;226:326–31.

15. Papakostas GI, Fava M. Does the probability of receiving placebo influence clinical trial outcome? A meta-regression of double-blind, randomized clinical trials in MDD. Eur Neuropsychopharmacol. 2009 Jan;19(1):34–40.

16. Page MJ, McKenzie JE, Bossuyt PM, Boutron I, Hoffmann TC, Mulrow CD, et al. The PRISMA 2020 statement: an updated guideline for reporting systematic reviews. BMJ. 2021 Mar 29;n71.

