## Supplementary Code for "Quantifying placebo response on the MADRS scale in MDD monotherapy trials": build_supplementary_workbook.py

```
"""Combine the supplementary data tables into one Excel workbook for upload.

Reads   ../supplementary_data/TableS1_*.tsv ... TableS7_*.csv
Writes  ../supplementary_data/SupplementaryTables_S1-S7.xlsx
        (a Contents sheet, then one sheet per table, named "Table S1" ... "Table S7")

Values are copied as-is from the TSV/CSV files (no formulas); empty or NA cells are left blank.
Run build_tables_s6_s7.py first so Tables S6 and S7 are current.
"""
import re
from pathlib import Path

import pandas as pd
from openpyxl import Workbook
from openpyxl.styles import Alignment, Font, PatternFill
from openpyxl.utils import get_column_letter

HERE = Path(__file__).resolve().parent
DATADIR = HERE.parent / "supplementary_data"
OUT = DATADIR / "SupplementaryTables_S1-S7.xlsx"

DESCRIPTION = {  # same wording as the Supplementary Tables legends in the manuscript
    1: "Trial locations for the Cipriani et al. (2018) trials, extracted from that paper's supplementary material: region and primary geography (US vs. ex-US).",
    2: 'Cleaned Cipriani et al. (2018) arm-level data (placebo and drug arms): publication year, number randomized, original measurement scale, baseline and change from baseline on MADRS (HAMD-17 arms converted), region, proportion randomized to placebo, and publication status.',
    3: 'Arm-level results for the ClinicalTrials.gov trials identified as described in Methods (drug, placebo, and device arms) before cleaning: outcome measure (MADRS or HAMD), mean change from baseline with its standard error and standard deviation, number of patients, year completed, and trial links.',
    4: 'Cleaned ClinicalTrials.gov placebo-arm data used in the analyses, adding the proportion of participants randomized to placebo and trial duration.',
    5: 'ClinicalTrials.gov trial arms reporting change from baseline on both MADRS and HAMD-17 (43 arms across 14 trials, before the exclusions described in Methods), used to fit the conversion between scales.',
    6: 'Sensitivity of the meta-regression associations between trial characteristics and placebo-arm MADRS change from baseline: estimates for each moderator under each sensitivity scenario (heterogeneity estimator, test, standard-error type, arm inclusion, and variance assumptions), fitted alone and adjusted for original measurement scale.',
    7: 'Associations between trial characteristics and placebo-arm MADRS change from baseline, without and with adjustment for baseline severity, each moderator fitted on the same Cipriani et al. arms.',
}

FONT = Font(name="Arial", size=10)
BOLD = Font(name="Arial", size=10, bold=True)
TITLE = Font(name="Arial", size=12, bold=True)
HDR_FILL = PatternFill("solid", fgColor="D9D9D9")

files = {}
for f in DATADIR.glob("TableS*_*.*"):
    m = re.match(r"TableS(\d+)_", f.name)
    if m and f.suffix in (".tsv", ".csv"):
        files[int(m.group(1))] = f
assert sorted(files) == list(range(1, 8)), sorted(files)

wb = Workbook()
toc = wb.active
toc.title = "Contents"
toc["A1"] = "Supplementary Tables S1-S7"
toc["A1"].font = TITLE
for col, h in enumerate(["Sheet", "Description", "Source file", "Rows", "Columns"], 1):
    c = toc.cell(row=3, column=col, value=h)
    c.font, c.fill = BOLD, HDR_FILL

for i, n in enumerate(sorted(files)):
    f = files[n]
    df = pd.read_csv(f, sep="\t" if f.suffix == ".tsv" else ",", low_memory=False)
    ws = wb.create_sheet(f"Table S{n}")
    for col, h in enumerate(df.columns, 1):
        c = ws.cell(row=1, column=col, value=str(h))
        c.font, c.fill = BOLD, HDR_FILL
        c.alignment = Alignment(wrap_text=True, vertical="top")
    for r, row in enumerate(df.itertuples(index=False), 2):
        for col, v in enumerate(row, 1):
            if pd.isna(v):
                continue
            c = ws.cell(row=r, column=col, value=v.item() if hasattr(v, "item") else v)
            c.font = FONT
    for col, h in enumerate(df.columns, 1):  # width from content, capped so long text wraps
        longest = max([len(str(h))] + [len(str(v)) for v in df.iloc[:, col - 1].dropna()])
        ws.column_dimensions[get_column_letter(col)].width = min(max(longest + 2, 8), 60)
    ws.freeze_panes = "A2"
    ws.auto_filter.ref = ws.dimensions

    r = 4 + i
    link = toc.cell(row=r, column=1, value=f"Table S{n}")
    link.hyperlink = f"#'Table S{n}'!A1"
    link.font = Font(name="Arial", size=10, color="0563C1", underline="single")
    for col, v in enumerate([DESCRIPTION[n], f.name, len(df), df.shape[1]], 2):
        c = toc.cell(row=r, column=col, value=v)
        c.font, c.alignment = FONT, Alignment(wrap_text=True, vertical="top")
    link.alignment = Alignment(vertical="top")

for col, w in zip("ABCDE", [12, 85, 42, 8, 9]):
    toc.column_dimensions[col].width = w
wb.save(OUT)
print("wrote", OUT)
```
