## Supplementary Code for "Quantifying placebo response on the MADRS scale in MDD monotherapy trials": build_tables_s6_s7.py

```
"""Build Tables S6 and S7 from ../metaregression_output/metareg_sensitivity.csv and
../metaregression_output/metareg_baseline_adjusted.csv.

Writes
  ../metaregression_output/TableS6_metaregression_sensitivity.docx   formatted landscape
      table (scale-adjusted estimates; 8 scenarios x 7 moderators, plus the MADRS-only
      scenario, which cannot be scale-adjusted, as a one-row table)
  ../supplementary_data/TableS6_MetaregressionSensitivity.csv        every scenario x
      moderator x adjustment level, in readable units
  ../metaregression_output/TableS7_baseline_adjustment.docx          formatted landscape
      table: each moderator fitted on the same arms without vs with baseline severity
  ../supplementary_data/TableS7_BaselineAdjustment.csv               the same, in readable units

Run placebo_metaregression.py first. The .docx packages are assembled by hand (no
python-docx / docx-js dependency).
"""
import zipfile
from pathlib import Path
from xml.sax.saxutils import escape

import pandas as pd

HERE = Path(__file__).resolve().parent
OUTDIR = HERE.parent / "metaregression_output"
DATADIR = HERE.parent / "supplementary_data"
OUT = OUTDIR / "TableS6_metaregression_sensitivity.docx"
OUT_S7 = OUTDIR / "TableS7_baseline_adjustment.docx"

# --------------------------------------------------------------------------
# 1. Format the numbers
# --------------------------------------------------------------------------
s = pd.read_csv(OUTDIR / "metareg_sensitivity.csv")
MOD_ORDER = ["year_c", "log2_n_c", "us", "prop_c", "weeks_c", "base_c", "unpub"]
MOD_LABEL = {"year_c": "Year\n(per year)", "log2_n_c": "Arm size\n(per doubling)",
             "us": "Geography\n(US vs ex-US)", "prop_c": "Proportion placebo\n(per 10 pp)",
             "weeks_c": "Duration\n(per week)", "base_c": "Baseline severity\n(per 5 MADRS pts)",
             "unpub": "Publication\n(unpublished vs published)"}
SCALE = {"prop_c": 0.1}  # raw slope is per 0->1; report per 10 percentage points

SCEN_ORDER = ["Primary: REML + Knapp-Hartung", "REML, Wald z (no KH adjustment)",
              "DerSimonian-Laird + Knapp-Hartung", "REML, cluster-robust by trial (CR1)",
              "Precision weights only (tau2 = 0), residual-scaled SE",
              "Exclude arms with imputed variance", "Endpoint->change r = 0.3",
              "Endpoint->change r = 0.7"]
SCEN_LABEL = {"Primary: REML + Knapp-Hartung": "Primary (REML, Knapp-Hartung)",
              "REML, Wald z (no KH adjustment)": "REML, Wald z tests",
              "DerSimonian-Laird + Knapp-Hartung": "DerSimonian-Laird τ²",
              "REML, cluster-robust by trial (CR1)": "Cluster-robust SE (by trial)",
              "Precision weights only (tau2 = 0), residual-scaled SE": "No between-trial variance (τ² = 0)",
              "Exclude arms with imputed variance": "Excl. arms with imputed variance",
              "Endpoint->change r = 0.3": "Baseline-endpoint r = 0.3",
              "Endpoint->change r = 0.7": "Baseline-endpoint r = 0.7"}


def f2(x):
    """2 decimals, but 3 when that would round a non-zero value to 0.00 / -0.00."""
    return f"{x:.3f}" if x != 0 and abs(x) < 0.005 else f"{x:.2f}"


def pfmt(p):
    return "p < 0.001" if p < 0.001 else f"p = {p:.3f}"


def cell_text(row):
    k = SCALE.get(row.moderator, 1.0)
    b, lo, hi, p = row.b * k, row.ci_lb * k, row.ci_ub * k, row.p
    return f"{f2(b)} ({f2(lo)}, {f2(hi)})\n{pfmt(p)}"


adj = s[s.adjustment == "+scale"]
main_rows = []
for sc in SCEN_ORDER:
    cells = [SCEN_LABEL[sc]]
    for m in MOD_ORDER:
        cells.append(cell_text(adj[(adj.scenario == sc) & (adj.moderator == m)].iloc[0]))
    main_rows.append(cells)

madrs = s[s.scenario == "MADRS-observed arms only"]
madrs_row = ["MADRS-observed arms only, unadjusted (n=42)"]
for m in MOD_ORDER:
    madrs_row.append(cell_text(madrs[madrs.moderator == m].iloc[0]))

header = ["Scenario"] + [MOD_LABEL[m] for m in MOD_ORDER]

# --------------------------------------------------------------------------
# 2. OOXML building blocks
# --------------------------------------------------------------------------
W = 'xmlns:w="http://schemas.openxmlformats.org/wordprocessingml/2006/main"'
RPR_BODY = '<w:rFonts w:ascii="Calibri" w:hAnsi="Calibri" w:cs="Calibri"/><w:sz w:val="16"/><w:szCs w:val="16"/>'   # table cells, 8 pt
RPR_HDR = '<w:rFonts w:ascii="Calibri" w:hAnsi="Calibri" w:cs="Calibri"/><w:b/><w:sz w:val="16"/><w:szCs w:val="16"/>'
RPR_TEXT = '<w:rFonts w:ascii="Calibri" w:hAnsi="Calibri" w:cs="Calibri"/><w:sz w:val="18"/><w:szCs w:val="18"/>'   # notes, 9 pt
RPR_TITLE = '<w:rFonts w:ascii="Calibri" w:hAnsi="Calibri" w:cs="Calibri"/><w:b/><w:sz w:val="22"/><w:szCs w:val="22"/>'


def p(text, rpr=RPR_BODY, space_after=160):
    runs = ""
    for i, line in enumerate(text.split("\n")):
        if i:
            runs += f'<w:r><w:rPr>{rpr}</w:rPr><w:br/></w:r>'  # <w:br/> must sit inside a run
        runs += f'<w:r><w:rPr>{rpr}</w:rPr><w:t xml:space="preserve">{escape(line)}</w:t></w:r>'
    return f'<w:p><w:pPr><w:spacing w:after="{space_after}"/></w:pPr>{runs}</w:p>'


def cell(text, width, rpr=RPR_BODY, shade=None):
    shd = f'<w:shd w:val="clear" w:color="auto" w:fill="{shade}"/>' if shade else ""
    return (f'<w:tc><w:tcPr><w:tcW w:w="{width}" w:type="dxa"/>{shd}'
            f'<w:vAlign w:val="center"/></w:tcPr>{p(text, rpr, space_after=0)}</w:tc>')


def row(cells, widths, rpr=RPR_BODY, shade=None, header=False):
    trpr = '<w:trPr><w:tblHeader/></w:trPr>' if header else ""
    return f'<w:tr>{trpr}' + "".join(cell(t, w, rpr, shade) for t, w in zip(cells, widths)) + '</w:tr>'


def table(header_row, body_rows, widths):
    borders = ('<w:tblBorders>'
               '<w:top w:val="single" w:sz="4" w:space="0" w:color="000000"/>'
               '<w:left w:val="single" w:sz="4" w:space="0" w:color="000000"/>'
               '<w:bottom w:val="single" w:sz="4" w:space="0" w:color="000000"/>'
               '<w:right w:val="single" w:sz="4" w:space="0" w:color="000000"/>'
               '<w:insideH w:val="single" w:sz="2" w:space="0" w:color="808080"/>'
               '<w:insideV w:val="single" w:sz="2" w:space="0" w:color="808080"/>'
               '</w:tblBorders>')
    grid = "".join(f'<w:gridCol w:w="{w}"/>' for w in widths)
    tbl_pr = (f'<w:tblPr><w:tblW w:w="{sum(widths)}" w:type="dxa"/>{borders}<w:tblLayout w:type="fixed"/>'
              '<w:tblCellMar><w:left w:w="60" w:type="dxa"/><w:right w:w="60" w:type="dxa"/></w:tblCellMar></w:tblPr>')
    rows_xml = row(header_row, widths, RPR_HDR, shade="D9D9D9", header=True)
    rows_xml += "".join(row(r, widths, RPR_BODY) for r in body_rows)
    return f'<w:tbl>{tbl_pr}<w:tblGrid>{grid}</w:tblGrid>{rows_xml}</w:tbl>'


# --------------------------------------------------------------------------
# 3. Assemble the document
# --------------------------------------------------------------------------
PAGE_W, PAGE_H, MARGIN = 15840, 12240, 720  # landscape US Letter, 0.5in margins
usable = PAGE_W - 2 * MARGIN
w_scenario = 2300
w_mod = (usable - w_scenario) // len(MOD_ORDER)
widths = [w_scenario] + [w_mod] * len(MOD_ORDER)

# ---- block 3: same-sample comparison without vs with baseline severity
adjb = pd.read_csv(OUTDIR / "metareg_baseline_adjusted.csv")
ROW_LABEL = {"year_c": "Year (per year)", "log2_n_c": "Arm size (per doubling)",
             "us": "Geography (US vs ex-US)", "prop_c": "Proportion placebo (per 10 pp)",
             "weeks_c": "Duration (per week)", "unpub": "Publication (unpublished vs published)"}


def est(b, lo, hi, pv, k):
    return f"{f2(b*k)} ({f2(lo*k)}, {f2(hi*k)}); {pfmt(pv)}"


adj_rows = []
for _, r in adjb.iterrows():
    k = SCALE.get(r.moderator, 1.0)
    adj_rows.append([ROW_LABEL[r.moderator], str(int(r.k)),
                     est(r.b_without, r.ci_lb_without, r.ci_ub_without, r.p_without, k),
                     est(r.b_with, r.ci_lb_with, r.ci_ub_with, r.p_with, k),
                     f"{r.tau2_without:.2f}", f"{r.tau2_with:.2f}"])
adj_header = ["Moderator", "Arms (k)", "Without baseline severity\nb (95% CI); p",
              "With baseline severity\nb (95% CI); p", "Residual τ²\nwithout", "Residual τ²\nwith"]
adj_widths = [3100, 1000, 3400, 3400, 1750, 1750]
assert sum(adj_widths) == usable, sum(adj_widths)

title = p("Table S6. Sensitivity of the meta-regression associations between trial "
          "characteristics and placebo-arm MADRS change from baseline.", RPR_TITLE, 120)
intro = p("Estimates are b (95% CI), p, from random-effects meta-regression of "
          "change from baseline (CfB) on MADRS, adjusted for original measurement "
          "scale (MADRS vs. HAMD-17-converted) unless noted. The primary analysis "
          "(row 1) uses REML for τ² and Knapp-Hartung-adjusted tests; "
          "subsequent rows vary the heterogeneity estimator, test, standard-error "
          "type, arm inclusion, or the baseline-endpoint correlation assumed for "
          "endpoint-score arms (see Methods). k = 147 placebo arms in most rows "
          "(139 for Year, since 8 unpublished trials lack a publication year; 146 "
          "for Duration, since 1 trial lacks a reported duration; k is reduced "
          "by 2 arms in the ‘excluded imputed variance’ row for moderators "
          "that include ClinicalTrials.gov arms). Baseline severity (130 arms) and "
          "publication status (131 arms) are available only for Cipriani arms: "
          "ClinicalTrials.gov arms do not record them, and one arm (Shipley1981) was "
          "excluded from baseline severity because its baseline exceeded the MADRS "
          "maximum of 60. Moderator-alone (unadjusted) estimates for every scenario "
          "are reported in the companion file TableS6_MetaregressionSensitivity.csv.",
          RPR_TEXT, 160)
note = p("The MADRS-observed-only sensitivity analysis (restricted to the 42 arms "
         "originally measured on MADRS) cannot be adjusted for scale, since all "
         "arms share the same scale; its unadjusted estimates are given below.",
         RPR_TEXT, 120)
title_s7 = p("Table S7. Associations between trial characteristics and placebo-arm MADRS "
             "change from baseline, without and with adjustment for baseline severity.",
             RPR_TITLE, 120)
intro_s7 = p("Estimates are b (95% CI), p, from random-effects meta-regression of change "
             "from baseline (CfB) on MADRS (REML, Knapp-Hartung-adjusted tests). Each "
             "moderator is fitted twice on exactly the same arms (Cipriani arms with "
             "baseline severity and that moderator), without and with baseline severity, "
             "so that the change reflects the adjustment and not the loss of the "
             "ClinicalTrials.gov arms. All models also adjust for original scale (MADRS vs. "
             "HAMD-17-converted); residual τ² is the between-trial variance left after the "
             "model (0.0 would be no heterogeneity). The same estimates are given in "
             "TableS7_BaselineAdjustment.csv.", RPR_TEXT, 160)
footer = p("See placebo_metaregression.py and validate_metaregression.R in the "
           "supplementary code for the full analysis and its validation against "
           "the metafor R package.", RPR_TEXT, 0)
gap = '<w:p><w:pPr><w:spacing w:before="160" w:after="160"/></w:pPr></w:p>'
sect = (f'<w:sectPr><w:pgSz w:w="{PAGE_W}" w:h="{PAGE_H}" w:orient="landscape"/>'
        f'<w:pgMar w:top="{MARGIN}" w:right="{MARGIN}" w:bottom="{MARGIN}" '
        f'w:left="{MARGIN}" w:header="720" w:footer="720" w:gutter="0"/></w:sectPr>')
body_content = (title + intro + table(header, main_rows, widths) + gap + note
                + table(header, [madrs_row], widths) + gap + footer)
body_content_s7 = title_s7 + intro_s7 + table(adj_header, adj_rows, adj_widths) + gap + footer


def package(body, doc_title):
    return {
    "[Content_Types].xml": (
        '<?xml version="1.0" encoding="UTF-8" standalone="yes"?>\n'
        '<Types xmlns="http://schemas.openxmlformats.org/package/2006/content-types">'
        '<Default Extension="rels" ContentType="application/vnd.openxmlformats-package.relationships+xml"/>'
        '<Default Extension="xml" ContentType="application/xml"/>'
        '<Override PartName="/word/document.xml" ContentType="application/vnd.openxmlformats-officedocument.wordprocessingml.document.main+xml"/>'
        '<Override PartName="/word/styles.xml" ContentType="application/vnd.openxmlformats-officedocument.wordprocessingml.styles+xml"/>'
        '<Override PartName="/word/settings.xml" ContentType="application/vnd.openxmlformats-officedocument.wordprocessingml.settings+xml"/>'
        '<Override PartName="/docProps/core.xml" ContentType="application/vnd.openxmlformats-package.core-properties+xml"/>'
        '<Override PartName="/docProps/app.xml" ContentType="application/vnd.openxmlformats-officedocument.extended-properties+xml"/>'
        '</Types>'),
    "_rels/.rels": (
        '<?xml version="1.0" encoding="UTF-8" standalone="yes"?>\n'
        '<Relationships xmlns="http://schemas.openxmlformats.org/package/2006/relationships">'
        '<Relationship Id="rId1" Type="http://schemas.openxmlformats.org/officeDocument/2006/relationships/officeDocument" Target="word/document.xml"/>'
        '<Relationship Id="rId2" Type="http://schemas.openxmlformats.org/package/2006/relationships/metadata/core-properties" Target="docProps/core.xml"/>'
        '<Relationship Id="rId3" Type="http://schemas.openxmlformats.org/officeDocument/2006/relationships/extended-properties" Target="docProps/app.xml"/>'
        '</Relationships>'),
    "word/document.xml": (
        '<?xml version="1.0" encoding="UTF-8" standalone="yes"?>\n'
        f'<w:document {W} xmlns:r="http://schemas.openxmlformats.org/officeDocument/2006/relationships">'
        f'<w:body>{body}{sect}</w:body></w:document>'),
    "word/_rels/document.xml.rels": (
        '<?xml version="1.0" encoding="UTF-8" standalone="yes"?>\n'
        '<Relationships xmlns="http://schemas.openxmlformats.org/package/2006/relationships">'
        '<Relationship Id="rId1" Type="http://schemas.openxmlformats.org/officeDocument/2006/relationships/styles" Target="styles.xml"/>'
        '<Relationship Id="rId2" Type="http://schemas.openxmlformats.org/officeDocument/2006/relationships/settings" Target="settings.xml"/>'
        '</Relationships>'),
    "word/styles.xml": (
        '<?xml version="1.0" encoding="UTF-8" standalone="yes"?>\n'
        f'<w:styles {W}>'
        '<w:docDefaults><w:rPrDefault><w:rPr><w:rFonts w:ascii="Calibri" w:hAnsi="Calibri" w:cs="Calibri"/>'
        '<w:sz w:val="18"/><w:szCs w:val="18"/></w:rPr></w:rPrDefault>'
        '<w:pPrDefault><w:pPr><w:spacing w:after="0" w:line="240" w:lineRule="auto"/></w:pPr></w:pPrDefault>'
        '</w:docDefaults>'
        '<w:style w:type="paragraph" w:default="1" w:styleId="Normal"><w:name w:val="Normal"/><w:qFormat/></w:style>'
        '<w:style w:type="character" w:default="1" w:styleId="DefaultParagraphFont">'
        '<w:name w:val="Default Paragraph Font"/><w:semiHidden/><w:unhideWhenUsed/></w:style>'
        '<w:style w:type="table" w:default="1" w:styleId="TableNormal"><w:name w:val="Normal Table"/><w:tblPr/></w:style>'
        '</w:styles>'),
    "word/settings.xml": (
        '<?xml version="1.0" encoding="UTF-8" standalone="yes"?>\n'
        f'<w:settings {W}><w:defaultTabStop w:val="720"/></w:settings>'),
    "docProps/core.xml": (
        '<?xml version="1.0" encoding="UTF-8" standalone="yes"?>\n'
        '<cp:coreProperties xmlns:cp="http://schemas.openxmlformats.org/package/2006/metadata/core-properties" '
        'xmlns:dc="http://purl.org/dc/elements/1.1/" xmlns:dcterms="http://purl.org/dc/terms/" '
        'xmlns:xsi="http://www.w3.org/2001/XMLSchema-instance">'
        f'<dc:title>{doc_title}</dc:title><dc:creator>Claude</dc:creator></cp:coreProperties>'),
    "docProps/app.xml": (
        '<?xml version="1.0" encoding="UTF-8" standalone="yes"?>\n'
        '<Properties xmlns="http://schemas.openxmlformats.org/officeDocument/2006/extended-properties">'
        '<Application>Python</Application></Properties>'),
}
WRITE = __name__ == "__main__"  # importing this module just builds body_content(_s7)
if WRITE:
    for out, body, doc_title in [(OUT, body_content, "Table S6"), (OUT_S7, body_content_s7, "Table S7")]:
        with zipfile.ZipFile(out, "w", zipfile.ZIP_DEFLATED) as z:
            for name, xml in package(body, doc_title).items():
                z.writestr(name, xml)
        print("wrote", out)

# --------------------------------------------------------------------------
# 4. Companion CSV: every scenario x moderator x adjustment level, readable units
# --------------------------------------------------------------------------
LABEL = {"year_c": "Year (per year)", "log2_n_c": "Arm size (per doubling)",
         "us": "Geography (US vs ex-US)", "prop_c": "Proportion placebo (per 10 pp)",
         "weeks_c": "Duration (per week)", "base_c": "Baseline severity (per 5 MADRS points)",
         "unpub": "Publication (unpublished vs published)"}
scale = s.moderator.map(SCALE).fillna(1.0)
full = pd.DataFrame({
    "scenario": s.scenario, "moderator": s.moderator.map(LABEL), "adjustment": s.adjustment,
    "n_arms": s.k,
    "b_95ci": [f"{f2(b*k)} ({f2(lo*k)}, {f2(hi*k)})" for b, lo, hi, k in zip(s.b, s.ci_lb, s.ci_ub, scale)],
    "p_value": ["<0.001" if v < 0.001 else f"{v:.3f}" for v in s.p],
    "tau2_fitted_model": s.tau2})
s7 = pd.DataFrame({
    "moderator": adjb.moderator.map(LABEL), "n_arms": adjb.k.astype(int)})
for side in ("without", "with"):
    k = adjb.moderator.map(SCALE).fillna(1.0)
    s7[f"b_95ci_{side}_baseline"] = [f"{f2(b*kk)} ({f2(lo*kk)}, {f2(hi*kk)})" for b, lo, hi, kk in
                                     zip(adjb[f"b_{side}"], adjb[f"ci_lb_{side}"], adjb[f"ci_ub_{side}"], k)]
    s7[f"p_value_{side}_baseline"] = ["<0.001" if v < 0.001 else f"{v:.3f}" for v in adjb[f"p_{side}"]]
for side in ("without", "with"):
    s7[f"residual_tau2_{side}_baseline"] = adjb[f"tau2_{side}"]
if WRITE:
    full.to_csv(DATADIR / "TableS6_MetaregressionSensitivity.csv", index=False)
    print("wrote companion CSV:", len(full), "rows")
    s7.to_csv(DATADIR / "TableS7_BaselineAdjustment.csv", index=False)
    print("wrote Table S7 CSV:", len(s7), "rows")
```
