## Supplementary Code for "Quantifying placebo response on the MADRS scale in MDD monotherapy trials": cipriani_data_cleaning.R

```
library(tidyverse)
library(readxl)
library(janitor)
library(fuzzyjoin)

############################
#### conversion functions 
##############################

# from stone supplement
madrs_to_hamd = function(x) 1.92 + x*0.709 + -2.57e-5*x^3

# its inversion
hamd_to_madrs <- function(y) {
  # Define the function representing the equation
  cubic_equation <- function(x) {
    1.92 + 0.709 * x - 2.57e-5 * x^3 - y
  }
  
  # Use uniroot to find the root of the equation in a reasonable range
  # You may need to adjust the range based on the expected values of x
  root <- uniroot(cubic_equation, lower = -100, upper = 100)
  
  # Return the root
  return(root$root)
}

ss <- function(x, pattern, slot = 1, ...) {
  sapply(strsplit(x = x, split = pattern, ...), "[", slot)
}

#####################
## Cipriani Data ####
#####################

## read in data
dat = read_excel("../supplementary_data/Cipriani et al_GRISELDA_Lancet 2018_Open data.xlsx", 
                 sheet=1, skip=2)
dat = clean_names(dat)

## unpublished trials (regulatory/FDA or sponsor reports): flagged here from the raw
## year_published column, because as.numeric() below turns "unpublished" into NA
## and several of these trials are later given a hand-assigned year
dat$unpublished = tolower(trimws(as.character(dat$year_published))) == "unpublished"

## proportion of scales that had placebo arm
dat_plac = dat %>% filter(drug == "placebo")

## keep data with placebo arm
dat = dat %>% filter(study_id %in% dat_plac$study_id)

## make numeric
dat$no_randomised = as.numeric(dat$no_randomised)
dat = dat %>% filter(!is.na(no_randomised))

## proportion of randomized patients assigned to placebo, per study.
## Computed here, from ALL randomized arms, BEFORE arms with missing baseline or
## follow-up means are dropped below. (Computing it afterwards, from the filtered
## data, inflates it when an active arm lacks outcome data, e.g. Raft1981 became
## 7/7 = 1.0 instead of 7/19.)
dat = dat %>% group_by(study_id) %>%
  mutate(prop_plac = sum(no_randomised[drug == "placebo"]) / sum(no_randomised)) %>%
  ungroup()

#######################
##### try to get word doc tables with trial info

locations = read_tsv("../supplementary_data/TableS1_CiprianiRegionsExtracted.tsv")
locations = clean_names(locations)
locations = locations %>% rename(study_id =study)

####################
## clean some up ###
####################

## CL code
locations$study_id[grep("^CL", locations$study_id)] = ss(locations$study_id[grep("^CL", locations$study_id)], " ")
locations$study_id[grep("^CL", locations$study_id)] = sapply(locations$study_id[grep("^CL", locations$study_id)],
                                                             function(x) paste(substr(x,1,3), substr(x,4,8), substr(x,9,11), sep="-"))

locations$study_id[locations$study_id == "Ban 1998"] = "Ban1998 (Study 008)" 

locations$study_id[locations$study_id == "Clayton 2013"] = "Clayton2013 (NCT01121484)"

locations$study_id[locations$study_id == "Dunbar 1993a Rickels 1989, Rickels 1992, PAR 02001 FDA) 1993"] = "Dunbar1993a (Claghorn1992, Rickels1989, Rickels1992, PAR 02-001 - FDA)"
locations$study_id[locations$study_id == "Dunbar 1993b"] = "Dunbar1993b  (Claghorn1992, PAR 02-002 - FDA)"
locations$study_id[locations$study_id == "Dunbar 1993c PAR 02003 FDA) 1993"] = "Dunbar1993c  (Smith1992, PAR 02-003 - FDA)"

locations$study_id[locations$study_id == "Detke 2004 Study Group A) 2004"] = "Detke2004 (HMAY Study Group A)"

locations$study_id[locations$study_id == "Fabre 1979 Other"] = "Fabre1979"
locations$study_id[locations$study_id == "Other 17 Fava 1998"] = "Fava1998"
locations$study_id[locations$study_id == "Feighner 1979 Feighne"] = "Feighner1979"
locations$study_id[locations$study_id == "Feighner 1980 Feighne"] = "Feighner1980"
locations$study_id[locations$study_id == "Feighner 1984 Feighne"] = "Feighner1984"

locations$study_id[locations$study_id == "Feighner 1993a PAR 03 FDA) 1993"] = "Feighner1993a (Feighner 1989c PAR 03 001 - FDA)" 
locations$study_id[locations$study_id == "Feighner 1993c FDA) 1993"] = "Feighner1993c (PAR 03 003 - FDA)"
locations$study_id[locations$study_id == "Feighner 1993d PAR 03 FDA) 1993"] = "Feighner1993d (Shrivastava1992 PAR 03 004 - FDA)"
locations$study_id[locations$study_id == "Feighner 1993e PAR 03 FDA) 1993"] = "Feighner1993e (Peselow1989 PAR 03 005 - FDA)" 
locations$study_id[locations$study_id == "Feighner 1993f PAR 03 FDA) 1993"] = "Feighner1993f (Fabre1992 PAR 03 006 - FDA)" 
locations$study_id[locations$study_id == "Feighner 1999 FDA) 1999"] = "Feighner1999 (Study 91206 FDA)"

locations$study_id[locations$study_id == "Hewett 2010a"] = "Hewett2010a (AK130940) (NCT00093288)"
locations$study_id[locations$study_id == "Hewett 2010b"] = "Hewett2010b (AK130939)"

locations$study_id[locations$study_id == "Jefferson 2006 IDSIVR30 46.00"] = "Jefferson2006"

locations$study_id[locations$study_id == "Keller 2006a NCT00035009) 2006"] = "Keller2006a (Study059) (NCT00035009)"
locations$study_id[locations$study_id == "Keller 2006b"] = "Keller2006b (Study061) (NCT00035295)"
locations$study_id[locations$study_id == "Keller 2006c"] = "Keller2006c (Study062) (NCT00048607)"

locations$study_id[locations$study_id == "Haffmans 1996) Tollefson 1995"] = "Tollefson1995"
locations$study_id[locations$study_id == "Mendels 1999 FDA) 1999"] = "Mendels1999 (Study 85A - FDA)"

locations$study_id[locations$study_id == "Study 62a MILD 1990"] = "Study 62a (FDA) - MILD depression (Dunlop1990)"

locations$study_id[locations$study_id == "Stark 1985 FDA) 1985"] = "Stark1985 (Study 27 - FDA)"

locations$study_id[locations$study_id == "Reimherr 1998 FDA203) 1998"] = "Reimherr1998 (WELL203, FDA203)"

locations$study_id[locations$study_id == "PAR 01 FDA) 1989"] = "PAR 01 001 (GSK & FDA)"

locations$study_id[locations$study_id == "Mahableshwark 2015b NCT01179516) 2015"] = "Mahableshwarkar2015b (317, NCT01179516)"

locations$study_id[locations$study_id == "Mahableshwark 2015c"] = "Mahableshwarkar2015c (NCT01564862)"

locations$study_id[locations$study_id == "MY1043/BRL 029060/115"] = "MY-1045/BRL-029060/1 (PAR 128)"

### get unique site lists
dat_uniq = dat %>% select(study_id, year_published) %>% distinct()

## split by match
dat_uniq_match = dat_uniq %>% filter(study_id %in% locations$study_id)
dat_uniq_nomatch = dat_uniq %>% filter(!study_id %in% locations$study_id)

## get matches first
dat_uniq_match  = dat_uniq_match %>% left_join(locations)

## then fuzzy match
site_match = stringdist_join(dat_uniq_nomatch, 
                             locations, mode = "left", ignore_case = TRUE,
                             method = "jw", 
                             max_dist = 99, 
                             distance_col = "dist") %>%
  group_by(study_id.x) %>%
  slice_min(order_by = dist, n = 1)

## pull back out
dat_uniq_nomatch = site_match %>% 
  select(study_id = study_id.x, 
         year_published, region, us) %>%
  distinct()

## and recombine
dat_uniq = rbind(dat_uniq_match, dat_uniq_nomatch)
dat = dat %>% left_join(dat_uniq)


## summary stats
sum(dat$no_randomised)
length(unique(dat$study_id))

## study endpoints
dat %>% select(study_id, scale) %>% distinct() %>%
  group_by(scale) %>% summarise(n = n()) %>%
  mutate(freq = n / sum(n)) %>% arrange(desc(n))

###########
# get placebo effects, hamd17 or madrs
############

# clean up and convert to numeric
dat = dat %>% rename(mean_base = mean_15, mean_follow = mean_18)
dat$mean_base = as.numeric(dat$mean_base)
dat$mean_follow = as.numeric(dat$mean_follow)
## keep with data
dat = dat %>% filter(!is.na(mean_base), !is.na(mean_follow))
dat$sd = as.numeric(dat$sd)

## split by scale## splisdt by scale
dat_hamd17 = dat %>% filter(scale == "HAMD17") 
dat_madrs = dat %>% filter(scale == "MADRS")

## clean up madrs first ##
dat_madrs$madrs_cfb = ifelse(dat_madrs$mean_follow < 0, 
                             dat_madrs$mean_follow,
                             dat_madrs$mean_follow - dat_madrs$mean_base)

## sd check
madrs_sds = dat_madrs %>% filter(dat_madrs$mean_follow < 0, drug == "placebo") %>% 
  select(study_id, no_randomised, madrs_cfb, sd)

## filter the rest
dat_madrs = dat_madrs %>% rename(madrs_base = mean_base) %>%
  select(study_id, year_published, drug,no_randomised,scale,
         madrs_base, madrs_cfb, region, us, prop_plac, unpublished)


## then hamd, first baseline
dat_hamd17$madrs_base = sapply(dat_hamd17$mean_base, hamd_to_madrs)

## then those w/ score reported
dat_hamd17_score = dat_hamd17 %>% filter(mean_follow > 0)
dat_hamd17_score$madrs_follow = sapply(dat_hamd17_score$mean_follow, 
                                       hamd_to_madrs)
dat_hamd17_score = dat_hamd17_score %>% 
  mutate(madrs_cfb = madrs_follow - madrs_base) %>% 
  select(study_id, year_published, drug,no_randomised,
         scale,madrs_base, madrs_cfb, region, us, prop_plac, unpublished)

## and those without
dat_hamd17_chg = dat_hamd17 %>% filter(mean_follow < 0) %>%
  mutate(mean_follow = mean_follow + mean_base)
dat_hamd17_chg$madrs_follow = sapply(dat_hamd17_chg$mean_follow, 
                                     hamd_to_madrs)
dat_hamd17_chg = dat_hamd17_chg %>% 
  mutate(madrs_cfb = madrs_follow - madrs_base) %>%
  select(study_id, year_published, drug,no_randomised,scale,
         madrs_base, madrs_cfb, region, us, prop_plac, unpublished)


#### combine back
dat_clean = rbind(dat_madrs, dat_hamd17_chg, dat_hamd17_score)

## other labels  ###
dat_clean$drug_label = sapply(strsplit(dat_clean$drug, " "), "[[", 1)
dat_clean$year_published = as.numeric(dat_clean$year_published)

## fix a few years
dat_clean$year_published[dat_clean$study_id == "Study 89306 (FDA)"] = 1984
dat_clean$year_published[dat_clean$study_id == "Ninan2003 (poster SCT-MD-26)"] = 2003
dat_clean$year_published[grep("NCT01255787", dat_clean$study_id)] = 2012
dat_clean$year_published[grep("Montgomery1992", dat_clean$study_id)] = 1992
dat_clean$year_published[grep("03A0A-004A", dat_clean$study_id)] = 1994
dat_clean$year_published[grep("NCT00048204", dat_clean$study_id)] = 2003
dat_clean$year_published[grep("NCT01355081", dat_clean$study_id)] = 2012
dat_clean$year_published[grep("NCT00463242", dat_clean$study_id)] = 2008
dat_clean$year_published[grep("AK1102365", dat_clean$study_id)] = 2008
dat_clean$year_published[grep("FDA 246", dat_clean$study_id)] = 2002
dat_clean$year_published[grep("FDA 247", dat_clean$study_id)] = 2002
dat_clean$year_published[grep("FDA 248", dat_clean$study_id)] = 2002
dat_clean$year_published[grep("Study F1J-MC-HMAQ", dat_clean$study_id)] = 2001

### write out
write_csv(dat_clean, "../supplementary_data/TableS2_ciprianiDataCleaned.csv")
```
