## Supplementary Code for "Quantifying placebo response on the MADRS scale in MDD monotherapy trials": ctgov_data_cleaning.R

```
library(tidyverse)
library(readxl)
library(janitor)
library(fuzzyjoin)

############################
#### conversion functions 
##############################

# from stone supplement
madrs_to_hamd = function(x) 1.92 + x*0.709 + -2.57e-5*x^3

# from chatgpt
hamd_to_madrs <- function(y) {
  # Define the function representing the equation
  cubic_equation <- function(x) {
    1.92 + 0.709 * x - 2.57e-5 * x^3 - y
  }
  
  # Use uniroot to find the root of the equation in a reasonable range
  # You may need to adjust the range based on the expected values of x
  root <- uniroot(cubic_equation, lower = -100, upper = 100)
  
  # Return the root
  return(root$root)
}

ss <- function(x, pattern, slot = 1, ...) {
  sapply(strsplit(x = x, split = pattern, ...), "[", slot)
}

#################
## CT.gov data ##
#################


### read back in manually updated table
dat_arm = read_tsv("../supplementary_data/TableS3_CTgov_Raw.tsv")

## make numeric
dat_arm$mean_lsm_or_arithmetic = as.numeric(dat_arm$mean_lsm_or_arithmetic)
dat_arm$se = as.numeric(dat_arm$se)
dat_arm$sd = as.numeric(dat_arm$sd)
dat_arm$armpatientcount = as.numeric(dat_arm$armpatientcount)
dat_arm$completedpatientcount = as.numeric(dat_arm$completedpatientcount)

## drop studies without lsmd
dat_arm = dat_arm %>% filter(!is.na(mean_lsm_or_arithmetic))

#### get study level fraction of placebo
frac_plac = dat_arm %>% group_by(nct_id) %>% 
    summarise(num_plac = sum(armpatientcount[armtype_derived == "PLACEBO"]), n = sum(armpatientcount)) %>%
    mutate(prop_plac = num_plac/n) %>% select(nct_id, prop_plac)

## just placebo
dat_placebo = dat_arm %>% filter(armtype_derived == "PLACEBO") %>% left_join(frac_plac)

## fix positives
dat_placebo$mean_lsm_or_arithmetic[dat_placebo$mean_lsm_or_arithmetic > 0] = -1*dat_placebo$mean_lsm_or_arithmetic[dat_placebo$mean_lsm_or_arithmetic > 0] 
dat_placebo$se[is.na(dat_placebo$se)] = dat_placebo$sd[is.na(dat_placebo$se)]/sqrt(dat_placebo$armpatientcount[is.na(dat_placebo$se)])
dat_placebo$se[is.na(dat_placebo$se)] = 0

## drop stage 2 from NCT03188185 (since PBO nonresponders)
dat_placebo = dat_placebo %>% filter(armtitle != "S2: Placebo")

## keep 8 day for 
dat_placebo = dat_placebo %>% filter(!(armtitle == "Placebo Daily" & nct_id == "NCT03726658"))

## better labels
dat_placebo$plac_label = c("Sham-tDCS+Placebo", "Saline", "Saline", "Placebo",
                           "CBT", "Sham-tDCS+CBT", rep("Placebo", 14), "Sham-tDCS", "Placebo")

# dat_placebo %>% select(nct_id, measuredefinition_armdefinition) %>% print(n=23)

## efficacy evaluation timing
dat_placebo$duration_days = c(70, 42, 52, 56, 42, 
                              42, 42, 35, 42, 21,
                              15, 8 , 56, 42, 56,
                              56, 42, 56, 15, 56,
                              112, 28)
dat_placebo$duration_wks = floor(dat_placebo$duration_days / 7)

## make label for forest plot
dat_placebo = dat_placebo %>% 
  mutate(label = paste0(yearcompleted, " / ",
                        plac_label, " / n=", armpatientcount, " / ",
                        duration_wks,  " wks / ", nct_id))
## arrange by duration
dat_placebo = dat_placebo %>% arrange(measuretype_derived, armpatientcount)
dat_placebo$measuretype_derived[dat_placebo$measuretype_derived == "HAMD"] = "HAMD-17"


write_tsv(dat_placebo, file = "../supplementary_data/TableS4_CTgovDataClean.tsv")
```
