## Supplementary Code for "Quantifying placebo response on the MADRS scale in MDD monotherapy trials": madrs_hamd_conversion.R

```
library(tidyverse)
library(janitor)
library(readxl)
library(ggforce)
library(lmerTest)
library(broom.mixed)
library(ggpmisc)

##################
## read in conversion data
dat_conv = read_tsv("../supplementary_data/TableS5_CTgov_bothScales.tsv")
nrow(dat_conv)
length(unique(dat_conv$nctid))

### drop a few studies
dat_conv = dat_conv %>% filter(nctid != "NCT00596817", ## relapse study
                               !grepl("_S2$", arm)) ## non-response phase

nrow(dat_conv)
length(unique(dat_conv$nctid))
## fit model
f_conv_lm = lm(MEAN_MADRS ~ MEAN_HAMD17, data = dat_conv)
tidy(f_conv_lm)
signif(predict(f_conv_lm, data.frame(MEAN_HAMD17=-8.02))[1],3)

f_conv_lm_wt = lm(MEAN_MADRS ~ MEAN_HAMD17, 
               data = dat_conv, weights = ANALYZED_N_HAMD17)
## plot
pp_conv = dat_conv %>% 
  ggplot(aes(x = MEAN_HAMD17, y = MEAN_MADRS)) + 
  geom_point(aes(colour = nctid, size=ANALYZED_N_HAMD17)) + 
  scale_size(range = c(1,4)) + geom_smooth(method = "lm") +
  ggtitle(paste("Arms from", length(unique(dat_conv$nctid)), 
                "MDD Trials with MADRS and HAMD-17 Endpoints")) +
  labs(size="Arm_N", colour = "TrialID", 
       x = "Mean HAMD-17 CfB", y = "Mean MADRS CfB") +
  theme_bw() + theme(text = element_text(size = 14)) + ylim(-20,-5) 


## check model
leucht = read_csv("../../data/Leucht_data_cfb.csv")
f_leucht = lm(MADRS ~ HAMD17, data = leucht)
tidy(f_leucht)

########################
## check placebo only ##
########################


## plot
dat_conv_plac = dat_conv %>% filter(grepl("placebo", arm, ignore=TRUE),
                                !is.na(MEAN_HAMD17), !is.na(MEAN_MADRS)) 

pp_conv_placebo = dat_conv_plac %>%
  ggplot(aes(x = MEAN_HAMD17, y = MEAN_MADRS)) + 
  geom_point(aes(colour = nctid, size=ANALYZED_N_HAMD17)) + 
  scale_size(range = c(1,4)) + geom_smooth(method = "lm") +
  ggtitle(paste("Placebo Arms from", length(unique(dat_conv_plac$nctid)), 
                "MDD Trials with MADRS and HAMD-17")) +
  labs(size="Arm_N", colour = "TrialID", 
       x = "Mean HAMD-17 CfB", y = "Mean MADRS CfB") +
  theme_bw() + theme(text = element_text(size = 14)) + 
  ylim(-20,-5) 


f_conv_placebo = lm(MEAN_MADRS ~ MEAN_HAMD17, 
                    data = dat_conv_plac)
tidy(f_conv_placebo)
signif(predict(f_conv_placebo, data.frame(MEAN_HAMD17=-8.02))[1],3)

f_conv_placebo_wt = lm(MEAN_MADRS ~ MEAN_HAMD17, 
                       data = dat_conv_plac, weights = ANALYZED_N_HAMD17)

################
## both in a single panel
dat_conv$Set = "A. Drug+Placebo"
dat_conv_plac$Set = "B. Placebo-Only"
dat_conv_both = bind_rows(dat_conv, dat_conv_plac)


pp_conv_both = dat_conv_both %>%
  ggplot(aes(x = MEAN_HAMD17, y = MEAN_MADRS)) + 
  geom_point(aes(colour = nctid, size=ANALYZED_N_HAMD17)) + 
  scale_size(range = c(1,4)) + geom_smooth(method = "lm", fullrange=TRUE) +
  ggtitle(paste("Arms from", length(unique(dat_conv_both$nctid)), 
                "MDD Trials with both MADRS and HAMD-17 endpoints")) +
  labs(size="Arm_N", colour = "TrialID", 
       x = "Mean HAMD-17 CfB", y = "Mean MADRS CfB") +
  facet_wrap(~Set) + 
  theme_bw() + theme(text = element_text(size = 16)) + 
  stat_poly_eq(use_label(c("eq", "R2")))
  
ggsave(pp_conv_both, file = "plots/fig2_hamd_conversion_scatter.pdf", w = 12,h=6)
```
