## Supplementary Code for "Quantifying placebo response on the MADRS scale in MDD monotherapy trials": madrs_placebo_distribution.R

```
grlibrary(tidyverse)
library(janitor)

### read in cleaned data from cipriani
dat_clean = read_csv("data//cipriani_data_cleaned.csv")
dat_clean_plac = dat_clean %>% filter(drug_label == "placebo")

## filter to observed MADRS
madrs_older = dat_clean_plac %>% 
  filter(scale == "MADRS") %>%
  select(study_id, year_published, no_randomised, madrs_cfb)

madrs_older$year_published[madrs_older$study_id == "Study 89306 (FDA)"] = 1984
madrs_older$year_published[madrs_older$study_id == "Ninan2003 (poster SCT-MD-26)"] = 2003
madrs_older$year_published[grep("NCT01255787", madrs_older$study_id)] = 2012

####################
### read in ct.gov more recent data
madrs_recent = read_tsv("data/ctgov_clean_placebo_data.tsv") %>%
  filter(measuretype_derived == "MADRS") %>%
  select(study_id  = nct_id, year_published = yearcompleted ,
         no_randomised = armpatientcount, madrs_cfb = mean_lsm_or_arithmetic)


## combine
madrs_all = rbind(madrs_recent, madrs_older)

## plots
pp_all_hist = madrs_all %>% 
  ggplot(aes(x=madrs_cfb)) + 
  geom_histogram(bins=25, color = "black", fill = "lightblue") +
  ggtitle("Placebo Arms from MDD Monotherapy Trials using MADRS",
          subtitle = "42 Trials, Combined Cipriani & Recent NCT Data") + 
  labs(x = "Mean MADRS CfB", y="Trial/Arm Count") + 
  theme_bw() + theme(text = element_text(size = 12))


ggsave(pp_all_hist, file = "plots/fig1_madrs_placebo_hist.pdf", w = 6,h=3.5)


## summarize
madrs_all %>% 
  summarise(n_arms = n(), n_subj = sum(no_randomised),
            mean_cfb = mean(madrs_cfb), 
            wtmean_cfb = weighted.mean(madrs_cfb, w = no_randomised), 
            sd_cfb = sd(madrs_cfb))
```
