## Supplementary Code for "Quantifying placebo response on the MADRS scale in MDD monotherapy trials": placebo_associations.R

```
library(tidyverse)
library(janitor)
library(ggpubr)

#########################
### read in cleaned data from cipriani
dat_clean = read_csv("../supplementary_data/TableS2_ciprianiDataCleaned.csv")

## proportion placebo: prop_plac (share of randomized patients on placebo) is computed
## in cipriani_data_cleaning.R from all randomized arms, before arms with missing
## outcome data are dropped; recomputing it here from the filtered data would
## overstate it (e.g. Raft1981 would be 7/7 instead of 7/19)
dat_clean_plac = dat_clean %>% filter(drug_label == "placebo")

## filter to MADRS
madrs_older = dat_clean_plac %>% 
  select(study_id, year_published, us, region, 
         no_randomised, madrs_cfb, scale, prop_plac)

##############################
### read in ct.gov more recent data
madrs_recent = read_tsv("../supplementary_data/TableS4_CTgovDataClean.tsv") %>%
  filter(measuretype_derived == "MADRS") %>%
  select(study_id  = nct_id, year_published = yearcompleted ,
         no_randomised = armpatientcount, madrs_cfb = mean_lsm_or_arithmetic, us,
         scale = measuretype_derived, prop_plac )


## combine
madrs_all = bind_rows(madrs_older, madrs_recent)

#################
# associations ##
#################

## year
pp_year = madrs_all %>% 
        ggplot(aes(x = year_published, y = madrs_cfb)) +
        geom_point(aes(color = scale), size=3) + 
  stat_cor(label.y.npc = 0.1, label.x.npc = 0.7, size=6) +
        geom_smooth(method = "lm", fullrange=TRUE, color = "black") +
      labs(size="Arm_N", colour = "Original\nScale", 
          x = "Year Published", y = "Mean MADRS CfB") +
  theme_bw() + theme(text = element_text(size = 16)) 
ggsave(pp_year, file = "plots/fig3/fig3_overtime.pdf",h=5,w=10)

pp_year_byScale = madrs_all %>% 
  ggplot(aes(x = year_published, y = madrs_cfb)) +
  geom_point(aes(color = scale), size=3) + 
  stat_cor(label.y.npc = 0.1, label.x.npc = 0.4, size=6) +
  geom_smooth(method = "lm", fullrange=TRUE, color = "black") +
  labs(size="Arm_N", colour = "Original\nScale", 
       x = "Year Published", y = "Mean MADRS CfB") +
  facet_wrap(~scale) + 
  theme_bw() + theme(text = element_text(size = 16)) 
ggsave(pp_year_byScale, file = "plots/fig3/fig3_overtime_byScale.pdf",h=5,w=10)


f_year = lm(madrs_cfb ~ year_published*scale , data = madrs_all)
tidy(f_year)

#############
## size
pp_num = madrs_all %>% 
  ggplot(aes(x = no_randomised, y = madrs_cfb)) +
  geom_point(aes(color = scale), size=3) + 
  stat_cor(label.y.npc = 0.1, label.x.npc = 0.7, size=6) +
  geom_smooth(method = "lm", fullrange=TRUE, color = "black") +
  labs(size="Arm_N", colour = "Original\nScale", 
       x = "Number Randomized", y = "Mean MADRS CfB") +
  scale_x_continuous(trans='log2') +
  theme_bw() + theme(text = element_text(size = 16)) 
ggsave(pp_num, file = "plots/fig3/fig3_numRand.pdf",h=5,w=10)

pp_num_byScale = madrs_all %>% 
  ggplot(aes(x = no_randomised, y = madrs_cfb)) +
  geom_point(aes(color = scale), size=3) + 
  stat_cor(label.y.npc = 0.1, label.x.npc = 0.4, size=6) +
  geom_smooth(method = "lm", fullrange=TRUE, color = "black") +
  labs(size="Arm_N", colour = "Original\nScale", 
       x = "Number Randomized", y = "Mean MADRS CfB") +
  scale_x_continuous(trans='log2') +
  theme_bw() + theme(text = element_text(size = 16)) +
  facet_wrap(~scale) 
ggsave(pp_num_byScale, file = "plots/fig3/fig3_numRand_byScale.pdf",h=5,w=10)

f_num = lm(madrs_cfb ~ log2(no_randomised)*scale , data = madrs_all)
tidy(f_num)


#############
## prop placebo, ~n arms
#############
pp_prop = madrs_all %>% 
  ggplot(aes(x = prop_plac, y = madrs_cfb)) +
  geom_point(aes(color = scale), size=3) + 
  stat_cor(label.y.npc = 0.1, label.x.npc = 0.7, size=6) +
  geom_smooth(method = "lm", fullrange=TRUE, color = "black") +
  labs(size="Arm_N", colour = "Original\nScale", 
       x = "Proportion Placebo", y = "Mean MADRS CfB") +
  theme_bw() + theme(text = element_text(size = 16)) 
ggsave(pp_prop, file = "plots/fig3/fig3_propPlac.pdf",h=5,w=10)

pp_prop_byScale = madrs_all %>% 
  ggplot(aes(x = prop_plac, y = madrs_cfb)) +
  geom_point(aes(color = scale), size=3) + 
  stat_cor(label.y.npc = 0.1, label.x.npc = 0.4, size=6) +
  geom_smooth(method = "lm", fullrange=TRUE, color = "black") +
  labs(size="Arm_N", colour = "Original\nScale", 
       x = "Proportion Placebo", y = "Mean MADRS CfB") +
  theme_bw() + theme(text = element_text(size = 16)) +
  facet_wrap(~scale) 
ggsave(pp_prop_byScale, file = "plots/fig3/fig3_propPlac_byScale.pdf",h=5,w=10)

f_prop = lm(madrs_cfb ~ prop_plac*scale , data = madrs_all)
tidy(f_prop)


############
## ex-us ###
############

## geography
pp_us = madrs_all %>% 
  ggplot(aes(x = us, y = madrs_cfb)) +
  geom_boxplot(outlier.shape = NA) + 
  geom_jitter(aes(color = scale), size=3, width=0.2) + 
  labs(size="Arm_N", colour = "Original\nScale", 
       x = "Primary Geography", y = "Mean MADRS CfB") +
  theme_bw() + theme(text = element_text(size = 16)) 
ggsave(pp_us, file = "plots/fig3/fig3_geography.pdf",h=5,w=10)

pp_us_byScale = madrs_all %>% 
  ggplot(aes(x = us, y = madrs_cfb)) +
  geom_boxplot(outlier.shape = NA) + 
  geom_jitter(aes(color = scale), size=3, width=0.2) + 
  labs(size="Arm_N", colour = "Original\nScale", 
       x = "Primary Geography", y = "Mean MADRS CfB") +
  facet_wrap(~scale) + 
  theme_bw() + theme(text = element_text(size = 16)) 
ggsave(pp_us_byScale, file = "plots/fig3/fig3_geography_byScale.pdf",h=5,w=10)

tidy(lm(madrs_cfb ~ us , data = madrs_all))

f_us = lm(madrs_cfb ~ us*scale , data = madrs_all)
tidy(f_us)

pp_region = madrs_all %>% 
  ggplot(aes(x = region, y = madrs_cfb)) +
  geom_boxplot(outlier.shape = NA) + 
  geom_jitter(aes(color = scale), size=2, width=0.2) + 
  labs(size="Arm_N", colour = "Original\nScale", 
       x = "Primary Geography", y = "Mean MADRS CfB") +
  theme_bw() + theme(text = element_text(size = 16),
                     axis.text.x = element_text(angle = 45, vjust = 1, hjust = 1))
```
