## Supplementary Code for "Quantifying placebo response on the MADRS scale in MDD monotherapy trials": placebo_metaregression.py

```
"""
Random-effects meta-regression of placebo-arm MADRS change from baseline.

Formal counterpart to the arm-level lm() fits in placebo_associations.R, intended
as a sensitivity analysis. Same data, same moderators (year, arm size, proportion
randomised to placebo, US vs ex-US, scale) plus trial duration, baseline severity (Cipriani
arms only) and published vs unpublished (Cipriani arms only), but each arm is weighted by its
precision and between-trial heterogeneity (tau^2) is estimated explicitly.

Inputs (../supplementary_data):
  TableS2_ciprianiDataCleaned.csv   placebo arms, Cipriani et al. 2018
  Cipriani ... Open data.xlsx       raw file; needed only for the arm SDs that the
                                    cleaning script drops
  TableS4_CTgovDataClean.tsv        recent CT.gov MADRS placebo arms

Outputs (../metaregression_output): analysis dataset, coefficient / model-fit /
sensitivity / leave-one-out tables (csv), a bubble-plot figure and a forest
plot of the sensitivity scenarios.

Run from anywhere:  python placebo_metaregression.py [--r 0.5]
"""
import argparse
import textwrap
import warnings
from dataclasses import dataclass
from pathlib import Path

import numpy as np
import pandas as pd
from patsy import dmatrix
from scipy import optimize, stats

import matplotlib
matplotlib.use("Agg")
import matplotlib.pyplot as plt

HERE = Path(__file__).resolve().parent
DATA = HERE.parent / "supplementary_data"
OUT = HERE.parent / "metaregression_output"
CIPRIANI_XLSX = DATA / "Cipriani et al_GRISELDA_Lancet 2018_Open data.xlsx"

# reference values for centring, so the intercept is the expected placebo change
# for a trial completed in 2000 with 100 placebo patients, 50% on placebo, 8 weeks
YEAR0, LOG2N0, PROP0, WEEKS0 = 2000, np.log2(100), 0.5, 8
BASE0, BASE_UNIT, MADRS_MAX = 30, 5, 60  # baseline centred at MADRS 30, scaled per 5 points;
                                         # baselines above the scale maximum are data errors

MODERATORS = {  # term in the design matrix -> label for tables; order sets panel
    "year_c": "Year (per year)",                       # (panel letters/order are set in _figure3_grid)
    "log2_n_c": "Placebo arm size (per doubling)",
    "us": "US vs ex-US",
    "prop_c": "Proportion placebo (0 -> 1)",
    "weeks_c": "Trial duration (per week)",
    "base_c": "Baseline severity (per 5 MADRS points)",   # Cipriani arms only
    "unpub": "Unpublished vs published",                  # Cipriani arms only; analysed but not plotted
}


# --------------------------------------------------------------------------
# 1. Data: one row per placebo arm, with effect size y and sampling variance vi
# --------------------------------------------------------------------------
def madrs_per_hamd_slope(madrs_mid):
    """dMADRS/dHAMD17 at a MADRS value, from the Stone et al. cubic used in the
    cleaning scripts: HAMD = 1.92 + 0.709*M - 2.57e-5*M^3."""
    return 1.0 / (0.709 - 3 * 2.57e-5 * madrs_mid**2)


def load_cipriani(r):
    """Placebo arms from Cipriani, with the SD of the *change* score on the
    MADRS scale.

    - Change scores (mean_follow < 0 in the raw file): the reported SD is used.
    - Endpoint scores: the reported SD is the SD of the final score. Assuming equal
      baseline/final SDs and baseline-final correlation r, the SD of change is
      SD_final * sqrt(2 * (1 - r)); r = 0.5 means SD_change = SD_final.
    - HAMD-17 arms: SD is multiplied by the local slope of the HAMD->MADRS
      conversion (delta method), evaluated midway between baseline and follow-up.
    """
    cl = pd.read_csv(DATA / "TableS2_ciprianiDataCleaned.csv")

    # share of randomised patients on placebo, computed in cipriani_data_cleaning.R
    # from ALL randomised arms (not just those with outcome data left after cleaning)
    if "prop_plac" not in cl or "unpublished" not in cl:
        raise ValueError("TableS2 lacks prop_plac / unpublished; rerun cipriani_data_cleaning.R")
    plc = cl[cl.drug_label == "placebo"].reset_index(drop=True)

    with warnings.catch_warnings():
        warnings.simplefilter("ignore")  # openpyxl "unknown extension" notice
        raw = pd.read_excel(CIPRIANI_XLSX, sheet_name=0, skiprows=2)
    raw = raw.loc[raw["Drug"] == "placebo", ["StudyID", "Mean.1", "SD", "Weeks"]]
    raw.columns = ["study_id", "mean_follow", "sd_raw", "weeks"]
    raw = raw.assign(mean_follow=pd.to_numeric(raw.mean_follow, errors="coerce"),
                     sd_raw=pd.to_numeric(raw.sd_raw, errors="coerce"),
                     weeks=pd.to_numeric(raw.weeks, errors="coerce"))  # '*' -> NaN
    d = plc.merge(raw, on="study_id", how="left", validate="one_to_one")

    is_change = d.mean_follow < 0
    sd = d.sd_raw * np.where(is_change, 1.0, np.sqrt(2 * (1 - r)))
    hamd = d.scale == "HAMD17"
    sd = np.where(hamd, sd * madrs_per_hamd_slope(d.madrs_base + d.madrs_cfb / 2), sd)

    if d.sd_raw.isna().any() or (d.sd_raw <= 0).any():
        raise ValueError("Cipriani placebo arms with missing / non-positive SD")

    basis = np.where(is_change, "change SD", f"endpoint SD, r={r}")
    basis = np.where(hamd, basis + ", HAMD17 rescaled", basis)
    return pd.DataFrame({
        "study_id": d.study_id, "source": "Cipriani", "scale": d.scale,
        "year": d.year_published, "n": d.no_randomised, "y": d.madrs_cfb,
        "sei": sd / np.sqrt(d.no_randomised), "prop_plac": d.prop_plac,
        "us": (d.us == "US").astype(int), "weeks": d.weeks,
        # baseline severity on the MADRS scale (HAMD-17 arms converted by the Stone et al.
        # cubic); a value above the MADRS maximum is a data error, so treat as missing
        "base_raw": d.madrs_base,
        "base": d.madrs_base.where(d.madrs_base.between(0, MADRS_MAX)),
        "unpub": d.unpublished.astype(float),
        "var_basis": basis, "var_imputed": False,
    })


def load_ctgov():
    """MADRS placebo arms from CT.gov. SE is used where reported, otherwise
    SD/sqrt(n). ctgov_data_cleaning.R wrote se = 0 when neither was available;
    those arms are flagged as missing here."""
    ct = pd.read_csv(DATA / "TableS4_CTgovDataClean.tsv", sep="\t")
    ct = ct[ct.measuretype_derived == "MADRS"].copy()
    se = ct.se.where(ct.se > 0)
    se = se.fillna(ct.sd / np.sqrt(ct.armpatientcount))
    basis = np.where(ct.se > 0, "CT.gov SE", np.where(ct.sd.notna(), "CT.gov SD/sqrt(n)", "missing"))
    return pd.DataFrame({
        "study_id": ct.nct_id, "source": "CT.gov", "scale": "MADRS",
        "year": ct.yearcompleted, "n": ct.armpatientcount, "y": ct.mean_lsm_or_arithmetic,
        "sei": se, "prop_plac": ct.prop_plac, "us": (ct.us == "US").astype(int),
        "weeks": ct.duration_wks,
        # not recorded in the CT.gov tables, so these arms drop out of models using them
        "base_raw": np.nan, "base": np.nan, "unpub": np.nan,
        "var_basis": basis, "var_imputed": se.isna(),
    })


def build_dataset(r=0.5):
    df = pd.concat([load_cipriani(r), load_ctgov()], ignore_index=True)
    # arms with no variance information: borrow the median SD of MADRS-native arms
    native = df[(df.scale == "MADRS") & ~df.var_imputed]
    sd_med = (native.sei * np.sqrt(native.n)).median()
    miss = df.var_imputed
    df.loc[miss, "sei"] = sd_med / np.sqrt(df.loc[miss, "n"])
    df.loc[miss, "var_basis"] = f"imputed SD={sd_med:.2f}"

    df["vi"] = df.sei**2
    df["hamd17"] = (df.scale == "HAMD17").astype(int)
    df["year_c"] = df.year - YEAR0
    df["log2_n_c"] = np.log2(df.n) - LOG2N0
    df["prop_c"] = df.prop_plac - PROP0
    df["weeks_c"] = df.weeks - WEEKS0
    df["base_c"] = (df.base - BASE0) / BASE_UNIT
    # year is missing for unpublished (FDA / industry) trials and weeks for one
    # Cipriani trial; models that use them are fit to complete cases, as lm() does
    cols = ["y", "vi", "log2_n_c", "prop_c", "us", "hamd17"]
    if df[cols].isna().any().any():
        raise ValueError(f"missing values in model columns:\n{df[cols].isna().sum()}")
    return df


# --------------------------------------------------------------------------
# 2. Meta-regression engine (model: y_i = x_i'b + u_i + e_i, u~N(0,tau2), e~N(0,v_i))
# --------------------------------------------------------------------------
def _gls(y, v, X, tau2):
    w = 1.0 / (v + tau2)
    xtwx = X.T @ (w[:, None] * X)
    vb = np.linalg.inv(xtwx)
    b = vb @ (X.T @ (w * y))
    resid = y - X @ b
    return w, b, vb, resid, xtwx


def _reml_negll(tau2, y, v, X):
    w, _, _, resid, xtwx = _gls(y, v, X, tau2)
    return 0.5 * (np.log(v + tau2).sum() + np.linalg.slogdet(xtwx)[1] + (w * resid**2).sum())


def _P_fixed(v, X):
    w = 1.0 / v
    xtw = X.T * w
    return np.diag(w) - xtw.T @ np.linalg.solve(xtw @ X, xtw)


def estimate_tau2(y, v, X, method):
    k, p = X.shape
    if method == "FE":
        return 0.0
    if method == "DL":
        P = _P_fixed(v, X)
        return max(0.0, (y @ P @ y - (k - p)) / np.trace(P))
    if method == "REML":
        hi = 10 * (np.var(y, ddof=1) + v.max())
        grid = np.linspace(0, hi, 400)
        vals = [_reml_negll(t, y, v, X) for t in grid]
        i = int(np.argmin(vals))
        lo, up = grid[max(i - 1, 0)], grid[min(i + 1, len(grid) - 1)]
        res = optimize.minimize_scalar(_reml_negll, bounds=(lo, up), args=(y, v, X),
                                       method="bounded", options={"xatol": 1e-10})
        return float(res.x) if res.fun <= vals[i] else float(grid[i])
    raise ValueError(method)


@dataclass
class MetaReg:
    names: list
    b: np.ndarray
    vb: np.ndarray          # covariance of b under the chosen test
    tau2: float
    df: float               # denominator df (inf for Wald z)
    test: str
    k: int
    QE: float
    QE_df: int
    I2: float
    method: str
    index: pd.Index         # rows of the input frame used (complete cases)

    @property
    def se(self):
        return np.sqrt(np.diag(self.vb))

    def _crit(self):
        return stats.norm.ppf(0.975) if np.isinf(self.df) else stats.t.ppf(0.975, self.df)

    def coef_table(self):
        z = self.b / self.se
        p = 2 * (stats.norm.sf(abs(z)) if np.isinf(self.df) else stats.t.sf(abs(z), self.df))
        c = self._crit()
        return pd.DataFrame({"term": self.names, "b": self.b, "se": self.se, "stat": z, "p": p,
                             "ci_lb": self.b - c * self.se, "ci_ub": self.b + c * self.se})

    def omnibus(self, terms):
        """Joint test that the named coefficients are all zero: chi-square for
        the Wald test, F for the Knapp-Hartung / robust tests."""
        idx = [self.names.index(t) for t in terms]
        qm = float(self.b[idx] @ np.linalg.solve(self.vb[np.ix_(idx, idx)], self.b[idx]))
        if np.isinf(self.df):
            return qm, stats.chi2.sf(qm, len(idx))
        return qm / len(idx), stats.f.sf(qm / len(idx), len(idx), self.df)


def fit_rma(df, formula, method="REML", test="knha", cluster=None, y="y", v="vi"):
    """Fit a (mixed-effects) meta-regression.

    method  tau^2 estimator: 'REML', 'DL', or 'FE' (tau^2 = 0)
    test    'z'      Wald z tests with model-based covariance
            'knha'   Knapp-Hartung: residual-scaled covariance, t(k - p) reference
            'robust' cluster-robust sandwich (CR1) with t(m - p), m = #clusters
    """
    Xdf = dmatrix(formula, df, return_type="dataframe")  # drops rows with NaN terms
    df = df.loc[Xdf.index]
    X, yv, vv = Xdf.to_numpy(float), df[y].to_numpy(float), df[v].to_numpy(float)
    k, p = X.shape
    tau2 = estimate_tau2(yv, vv, X, method)
    w, b, vb, resid, _ = _gls(yv, vv, X, tau2)

    if test == "z":
        df_den = np.inf
    elif test == "knha":
        vb, df_den = vb * (w * resid**2).sum() / (k - p), k - p
    elif test == "robust":
        groups = df[cluster].to_numpy()
        meat = np.zeros((p, p))
        for g in np.unique(groups):
            s = X[groups == g].T @ (w * resid)[groups == g]
            meat += np.outer(s, s)
        m = len(np.unique(groups))
        vb, df_den = m / (m - 1) * vb @ meat @ vb, m - p
    else:
        raise ValueError(test)

    Pf = _P_fixed(vv, X)
    QE = float(yv @ Pf @ yv)
    I2 = 100 * tau2 / (tau2 + (k - p) / np.trace(Pf))
    return MetaReg(list(Xdf.columns), b, vb, tau2, df_den, test, k, QE, k - p, I2, method, Xdf.index)


# --------------------------------------------------------------------------
# 3. Analyses
# --------------------------------------------------------------------------
def specs():
    """Model formulas: every moderator alone, adjusted for scale, and crossed
    with scale (the latter mirrors lm(y ~ x*scale) in the R script)."""
    out = {"null": "1", "scale": "hamd17"}
    for m in MODERATORS:
        out[f"{m} | alone"] = m
        out[f"{m} | +scale"] = f"{m} + hamd17"
        out[f"{m} | x scale"] = f"{m} * hamd17"
    out["all moderators + scale"] = "year_c + log2_n_c + prop_c + us + weeks_c + hamd17"
    # year is left out of this one: it is missing for 8 unpublished trials, which would
    # otherwise be dropped and make the published/unpublished contrast hard to estimate
    out["all excl. year + baseline + unpublished + scale"] = (
        "log2_n_c + prop_c + us + weeks_c + base_c + unpub + hamd17")
    return out


def tables_for_models(df, method="REML", test="knha"):
    coefs, fits = [], []
    for name, f in specs().items():
        m = fit_rma(df, f, method, test)
        null_tau2 = fit_rma(df.loc[m.index], "1", method, test).tau2  # same rows as m
        t = m.coef_table().assign(model=name)
        coefs.append(t)
        mods = [n for n in m.names if n != "Intercept"]
        qm, pqm = m.omnibus(mods) if mods else (np.nan, np.nan)
        r2 = max(0.0, 1 - m.tau2 / null_tau2) * 100 if null_tau2 > 0 and mods else np.nan
        fits.append({"model": name, "k": m.k, "tau2": m.tau2, "I2": m.I2, "QE": m.QE,
                     "QE_df": m.QE_df, "QE_p": stats.chi2.sf(m.QE, m.QE_df),
                     "omnibus_stat": qm, "omnibus_p": pqm, "R2_pct": r2})
    return pd.concat(coefs, ignore_index=True), pd.DataFrame(fits)


def ols_reference(df, formula):
    """Equal-weight OLS with classical SEs -- what lm() in the R script does."""
    return fit_rma(df.assign(vi_eq=1.0), formula, method="FE", test="knha", v="vi_eq")


def sensitivity(r_values=(0.3, 0.5, 0.7)):
    """Re-estimate each single-moderator slope under alternative assumptions."""
    base = build_dataset(0.5)
    scenarios = [  # label, data, method, test
        ("Primary: REML + Knapp-Hartung", base, "REML", "knha"),
        ("REML, Wald z (no KH adjustment)", base, "REML", "z"),
        ("DerSimonian-Laird + Knapp-Hartung", base, "DL", "knha"),
        ("REML, cluster-robust by trial (CR1)", base, "REML", "robust"),
        ("Precision weights only (tau2 = 0), residual-scaled SE", base, "FE", "knha"),
        ("Exclude arms with imputed variance", base[~base.var_imputed], "REML", "knha"),
        ("MADRS-observed arms only", base[base.hamd17 == 0], "REML", "knha"),
    ]
    scenarios += [(f"Endpoint->change r = {r}", build_dataset(r), "REML", "knha")
                  for r in r_values if r != 0.5]
    rows = []
    for label, d, method, test in scenarios:
        for mod in MODERATORS:
            for adj in ("alone", "+scale"):
                if adj == "+scale" and d.hamd17.nunique() < 2:
                    continue
                if d[mod].nunique() < 2:
                    continue
                f = mod if adj == "alone" else f"{mod} + hamd17"
                m = fit_rma(d, f, method, test, cluster="study_id")
                t = m.coef_table().set_index("term").loc[mod]
                rows.append({"scenario": label, "moderator": mod, "adjustment": adj, "k": m.k,
                             "b": t.b, "se": t.se, "ci_lb": t.ci_lb, "ci_ub": t.ci_ub, "p": t.p,
                             "tau2": m.tau2})
    return pd.DataFrame(rows)


def leave_one_out(df):
    """Slope of each moderator (adjusted for scale) when each arm is dropped in turn."""
    rows = []
    for mod in MODERATORS:
        f = f"{mod} + hamd17"
        full_fit = fit_rma(df, f)
        full = full_fit.coef_table().set_index("term").b[mod]
        d = df.loc[full_fit.index]
        est = np.array([fit_rma(d.drop(i), f).coef_table().set_index("term").b[mod]
                        for i in d.index])
        lo, hi = int(np.argmin(est)), int(np.argmax(est))
        rows.append({"moderator": mod, "b_full": full, "b_min": est[lo],
                     "arm_at_min": d.study_id.iloc[lo], "b_max": est[hi],
                     "arm_at_max": d.study_id.iloc[hi]})
    return pd.DataFrame(rows)


def baseline_adjustment(df, method="REML", test="knha"):
    """Does each moderator survive adjustment for baseline severity?

    Baseline is only available for Cipriani arms, so each moderator is fitted twice on
    exactly the same arms (those with baseline AND the moderator): once without and once
    with baseline. Comparing them separates the effect of adjusting for baseline from the
    effect of dropping the CT.gov arms. All models also adjust for original scale."""
    rows = []
    for mod in ("year_c", "log2_n_c", "us", "prop_c", "weeks_c", "unpub"):
        keep = df.dropna(subset=["base_c", mod])
        out = {"moderator": mod, "k": len(keep)}
        for tag, f in (("without", f"{mod} + hamd17"), ("with", f"{mod} + base_c + hamd17")):
            m = fit_rma(keep, f, method, test)
            t = m.coef_table().set_index("term").loc[mod]
            out.update({f"b_{tag}": t.b, f"ci_lb_{tag}": t.ci_lb, f"ci_ub_{tag}": t.ci_ub,
                        f"p_{tag}": t.p, f"tau2_{tag}": m.tau2})
        rows.append(out)
    return pd.DataFrame(rows)


# --------------------------------------------------------------------------
# 4. Figure: bubble plots of arm-level change against each moderator
# --------------------------------------------------------------------------
def bubble_figure(df, path):
    fig, axes = plt.subplots(2, 3, figsize=(15, 8))
    colors = {"MADRS": "#1f77b4", "HAMD17": "#e6862a"}
    labels = {"MADRS": "MADRS (observed)", "HAMD17": "HAMD-17 (converted to MADRS)"}
    x_raw = {"year_c": ("Year", df.year, YEAR0), "log2_n_c": ("Placebo arm size", df.n, None),
             "prop_c": ("Proportion placebo", df.prop_plac, PROP0),
             "us": ("Primary geography", df.us, None),
             "weeks_c": ("Trial duration (weeks)", df.weeks, WEEKS0)}
    size = 12 + 110 * (1 / df.sei) / (1 / df.sei).max()

    for ax, mod in zip(axes.flat, [m for m in MODERATORS if m in x_raw]):
        xlab, xv, centre = x_raw[mod]
        m = fit_rma(df, mod)
        xv = xv.loc[m.index]
        jit = np.random.default_rng(1).uniform(-0.12, 0.12, len(xv))
        xp = xv + jit if mod in ("us", "weeks_c") else xv
        for sc, g in df.loc[m.index].groupby("scale"):
            ax.scatter(xp[g.index], g.y, s=size[g.index], c=colors[sc], alpha=0.55,
                       edgecolor="k", linewidth=0.4, label=labels[sc])
        b, vb = m.b, m.vb
        if mod == "us":
            for val in (0, 1):
                est = b[0] + b[1] * val
                se = np.sqrt(vb[0, 0] + val * (2 * vb[0, 1] + vb[1, 1]))
                ax.errorbar(val + 0.28, est, yerr=m._crit() * se, fmt="D", color="k", capsize=4)
            ax.set_xticks([0, 1], ["ex-US", "US"])
            ax.set_xlim(-0.4, 1.5)
        else:
            grid = np.linspace(xv.min(), xv.max(), 100)
            xc = (np.log2(grid) - LOG2N0) if mod == "log2_n_c" else grid - centre
            Xg = np.column_stack([np.ones_like(xc), xc])
            fit = Xg @ b
            se = np.sqrt(np.einsum("ij,jk,ik->i", Xg, vb, Xg))
            ax.plot(grid, fit, "k-")
            ax.fill_between(grid, fit - m._crit() * se, fit + m._crit() * se, color="k", alpha=0.12)
            if mod == "log2_n_c":
                ax.set_xscale("log", base=2)
        p = m.coef_table().set_index("term").p[mod]
        ax.set_title(f"{MODERATORS[mod]}:  b = {b[1]:.2f}, p = {p:.3f}", fontsize=10)
        ax.set_xlabel(xlab)
        ax.set_ylabel("Mean MADRS change from baseline")
        ax.grid(alpha=0.25)
    for ax in axes.flat[len([m for m in MODERATORS if m in x_raw]):]:  # spare panel holds the legend
        ax.axis("off")
    h, l = axes[0, 0].get_legend_handles_labels()
    axes.flat[-1].legend(h, l, loc="center", fontsize=10, frameon=False, markerscale=1.3)
    fig.suptitle("Placebo-arm MADRS change: random-effects meta-regression (REML, Knapp-Hartung)\n"
                 "bubble area ~ precision; line/band = unadjusted fit with 95% CI", fontsize=11)
    fig.tight_layout()
    fig.savefig(path, dpi=200)
    plt.close(fig)


def _figure3_grid(df, path, fitter, title=None):
    """Shared renderer for the manuscript's 6-panel A-F correlate figure -- panel
    letters, ggplot-style colors, in-panel b/p annotation -- used for both the
    main-text meta-regression figure and the unweighted-OLS sensitivity version.
    `fitter(df, mod)` supplies the model fit for each moderator, so the two
    figures are pixel-identical apart from which fit (and its line/CI) is drawn."""
    # baseline severity leads (the expected relationship, cf. Stone et al.); publication
    # status is analysed (tables, text) but not plotted, so the figure is a full 2 x 3 grid
    order = ["base_c", "year_c", "log2_n_c", "us", "prop_c", "weeks_c"]
    letters = dict(zip(order, "ABCDEF"))
    binary = {"us": ("ex-US", "US"), "unpub": ("Published", "Unpublished")}
    colors = {"MADRS": "#00BFC4", "HAMD17": "#F8766D"}  # ggplot2 default 2-hue palette
    labels = {"MADRS": "MADRS", "HAMD17": "HAMD17"}
    x_raw = {"year_c": ("Year Published", df.year, YEAR0),
             "log2_n_c": ("Number Randomized", df.n, None),
             "us": ("Primary Geography", df.us, None),
             "prop_c": ("Proportion Placebo", df.prop_plac, PROP0),
             "weeks_c": ("Trial Duration (weeks)", df.weeks, WEEKS0),
             "base_c": ("Baseline Severity (MADRS)", df.base, BASE0),
             "unpub": ("Publication Status", df.unpub, None)}

    fig, axes = plt.subplots(2, 3, figsize=(16.5, 9.2))
    for ax, mod in zip(axes.flat, order):
        xlab, xv, centre = x_raw[mod]
        m = fitter(df, mod)
        xv = xv.loc[m.index]
        b, vb = m.b, m.vb
        p = m.coef_table().set_index("term").p[mod]

        if mod in binary:
            rng = np.random.default_rng(2)
            box = [df.y[m.index][xv == v] for v in (0, 1)]
            bp = ax.boxplot(box, positions=[0, 1], widths=0.5, showfliers=False,
                             medianprops={"color": "black"})
            for v, grp in zip((0, 1), box):
                jit = 0 + rng.uniform(-0.15, 0.15, len(grp))
                sub = df.loc[grp.index]
                for sc, g in sub.groupby("scale"):
                    ax.scatter(v + jit[sub.index.get_indexer(g.index)], g.y, s=26,
                               c=colors[sc], edgecolor="k", linewidth=0.3, alpha=0.85,
                               label=labels[sc], zorder=3)
            ax.set_xticks([0, 1], list(binary[mod]))
            ax.set_xlim(-0.6, 1.6)
            pstr = "p < 0.001" if p < 0.001 else (f"p = {p:.3f}" if p < 0.01 else f"p = {p:.2f}")
            stat = f"b = {b[1]:.2f}, {pstr}"
        else:
            rng = np.random.default_rng(3)
            jit = rng.uniform(-0.15, 0.15, len(xv)) if mod == "weeks_c" else 0.0
            xp = xv + jit
            for sc, g in df.loc[m.index].groupby("scale"):
                ax.scatter(xp[g.index], g.y, s=26, c=colors[sc], edgecolor="k",
                           linewidth=0.3, alpha=0.85, label=labels[sc], zorder=3)
            grid = np.linspace(xv.min(), xv.max(), 100)
            if mod == "log2_n_c":
                xc = np.log2(grid) - LOG2N0
            elif mod == "base_c":
                xc = (grid - BASE0) / BASE_UNIT
            else:
                xc = grid - centre
            Xg = np.column_stack([np.ones_like(xc), xc])
            fit = Xg @ b
            se = np.sqrt(np.einsum("ij,jk,ik->i", Xg, vb, Xg))
            ax.plot(grid, fit, color="black", zorder=2)
            ax.fill_between(grid, fit - m._crit() * se, fit + m._crit() * se,
                             color="grey", alpha=0.35, zorder=1)
            if mod == "log2_n_c":
                ax.set_xscale("log", base=2)
                ticks = [t for t in (16, 32, 64, 128, 256) if xv.min() <= t <= xv.max() * 1.3]
                ax.set_xticks(ticks, [str(t) for t in ticks])
                ax.minorticks_off()
            stat = f"b = {b[1]:.2f}, p = {p:.3f}" if p >= 0.001 else f"b = {b[1]:.2f}, p < 0.001"

        ax.text(0.05, 0.96, letters[mod], transform=ax.transAxes, fontsize=26,
                fontweight="bold", va="top", ha="left")
        ax.text(0.96, 0.05, stat, transform=ax.transAxes, fontsize=12, style="italic",
                va="bottom", ha="right")
        ax.set_xlabel(xlab, fontsize=11)
        ax.set_ylabel("Mean MADRS CfB", fontsize=11)
        ax.set_facecolor("white")
        for spine in ax.spines.values():
            spine.set_color("black")
        ax.grid(color="0.88", linewidth=0.8)
        ax.set_axisbelow(True)

    # no spare panel: the scale legend sits in panel A's empty lower-left corner
    h, l = axes.flat[0].get_legend_handles_labels()
    seen = dict(zip(l, h))
    axes.flat[0].legend(seen.values(), seen.keys(), title="Original Scale", loc="lower left",
                        fontsize=11, title_fontsize=11, frameon=True, framealpha=0.9,
                        edgecolor="0.8", markerscale=1.4)
    if title:
        fig.suptitle(title, fontsize=13)
    fig.patch.set_facecolor("white")
    fig.tight_layout(rect=(0, 0, 1, 0.95) if title else (0, 0, 1, 1))
    fig.savefig(path, dpi=220, facecolor="white")
    plt.close(fig)


def main_figure3(df, path):
    """Main-text Figure 3: the random-effects meta-regression fit (primary
    analysis), no embedded title (the caption lives in the manuscript text)."""
    _figure3_grid(df, path, fit_rma)


def figureSX_ols(df, path):
    """Supplementary Figure SX: the same 6 panels and b/p format as Figure 3, but
    fit by ordinary least squares (every arm weighted equally) -- the original,
    unweighted approach, now the sensitivity analysis."""
    _figure3_grid(df, path, ols_reference,
                  title="Figure SX. Sensitivity analysis: unweighted linear regression\n"
                        "(ordinary least squares; compare with Figure 3's meta-regression)")


def sensitivity_forest(sens, path):
    """Slope of each moderator under every sensitivity scenario (95% CI): filled
    markers = moderator alone, open = adjusted for scale."""
    scen = list(sens.scenario.unique())
    ypos = {sc: len(scen) - 1 - i for i, sc in enumerate(scen)}
    ncols = 4
    nrows = -(-len(MODERATORS) // ncols)
    fig, axes = plt.subplots(nrows, ncols, figsize=(4.3 * ncols + 2.5, 4.6 * nrows + 0.8), sharey=True)
    for ax, (mod, lab) in zip(axes.flat, MODERATORS.items()):
        for adj, dy, fill in (("alone", 0.12, True), ("+scale", -0.12, False)):
            d = sens[(sens.moderator == mod) & (sens.adjustment == adj)]
            y = d.scenario.map(ypos) + dy
            ax.errorbar(d.b, y, xerr=[d.b - d.ci_lb, d.ci_ub - d.b], fmt="o", ms=5, lw=1.2,
                        color="k", mfc="k" if fill else "white", capsize=2,
                        label="alone" if fill else "adjusted for scale")
        ax.axvline(0, color="grey", lw=0.8, ls="--")
        ax.axhline(len(scen) - 1.5, color="grey", lw=0.5)  # primary vs alternatives
        ax.set_title(lab, fontsize=10)
        ax.grid(axis="x", alpha=0.25)
    for ax in list(axes.flat)[len(MODERATORS):]:
        ax.axis("off")
    axes[0, 0].set_yticks(list(ypos.values()), [textwrap.fill(sc, 30) for sc in ypos])
    h, l = axes[0, 0].get_legend_handles_labels()
    fig.legend(h, l, loc="upper center", ncol=2, fontsize=9, frameon=False)
    fig.supxlabel("Change in mean MADRS change from baseline per unit of moderator (95% CI)", fontsize=10)
    fig.tight_layout(rect=[0, 0, 1, 0.95])
    fig.savefig(path, dpi=200)
    plt.close(fig)


# --------------------------------------------------------------------------
def main():
    ap = argparse.ArgumentParser(description=__doc__.split("\n")[1])
    ap.add_argument("--r", type=float, default=0.5,
                    help="assumed baseline-endpoint correlation for endpoint-score arms")
    a = ap.parse_args()
    OUT.mkdir(exist_ok=True)
    pd.set_option("display.width", 200, "display.max_columns", 30, "display.float_format", "{:.3f}".format)

    df = build_dataset(a.r)
    df.to_csv(OUT / "metareg_analysis_data.csv", index=False)
    print(f"{len(df)} placebo arms ({(df.source == 'Cipriani').sum()} Cipriani, "
          f"{(df.source == 'CT.gov').sum()} CT.gov); {df.study_id.nunique()} distinct trials; "
          f"{df.var_imputed.sum()} with imputed variance, {df.year.isna().sum()} without a year, "
          f"{df.weeks.isna().sum()} without a duration; r = {a.r}")
    bad = df[df.base_raw > MADRS_MAX]
    print(f"baseline severity available for {df.base.notna().sum()} arms (Cipriani only); "
          f"{len(bad)} set to missing because the baseline exceeds the MADRS maximum of {MADRS_MAX}: "
          f"{', '.join(f'{a} ({b:.1f})' for a, b in zip(bad.study_id, bad.base_raw))}")
    print(f"published status known for {df.unpub.notna().sum()} arms (Cipriani only): "
          f"{int(df.unpub.sum())} unpublished")
    print(df.groupby(["source", "scale"]).size().to_string(), "\n")

    coefs, fits = tables_for_models(df)
    coefs.to_csv(OUT / "metareg_coefficients.csv", index=False)
    fits.to_csv(OUT / "metareg_model_fit.csv", index=False)

    null = fit_rma(df, "1")
    ci = null.coef_table().iloc[0]
    print(f"Pooled placebo response (RE): {ci.b:.2f} MADRS points [{ci.ci_lb:.2f}, {ci.ci_ub:.2f}], "
          f"tau = {np.sqrt(null.tau2):.2f}, I2 = {null.I2:.1f}%, QE({null.QE_df}) = {null.QE:.0f}\n")

    # headline comparison with the R script's equal-weight lm()
    rows = []
    for mod, lab in MODERATORS.items():
        ols = ols_reference(df, mod).coef_table().set_index("term").loc[mod]
        for adj, f in (("alone", mod), ("+scale", f"{mod} + hamd17")):
            m = fit_rma(df, f).coef_table().set_index("term").loc[mod]
            ols_a = ols_reference(df, f).coef_table().set_index("term").loc[mod]
            rows.append({"moderator": lab, "adjust": adj,
                         "OLS b": ols_a.b, "OLS p": ols_a.p, "RE-MR b": m.b, "RE-MR se": m.se,
                         "CI lb": m.ci_lb, "CI ub": m.ci_ub, "RE-MR p": m.p})
    head = pd.DataFrame(rows)
    head.to_csv(OUT / "metareg_vs_ols.csv", index=False)
    print("Equal-weight OLS (as in placebo_associations.R) vs random-effects meta-regression:")
    print(head.to_string(index=False), "\n")
    print(fits.to_string(index=False), "\n")

    sens = sensitivity()
    sens.to_csv(OUT / "metareg_sensitivity.csv", index=False)
    for adj in ("alone", "+scale"):
        print(f"Sensitivity of the slope, moderator {adj} (b [p]):")
        s = sens[sens.adjustment == adj].assign(
            bp=lambda d: d.b.map("{:.3f}".format) + " [" + d.p.map("{:.3f}".format) + "]")
        print(s.pivot(index="scenario", columns="moderator", values="bp")
              .reindex([x for x in sens.scenario.unique() if x in set(s.scenario)]).to_string(), "\n")

    loo = leave_one_out(df)
    loo.to_csv(OUT / "metareg_leave_one_out.csv", index=False)
    print("Leave-one-arm-out range of the scale-adjusted slope:")
    print(loo.to_string(index=False), "\n")

    adjb = baseline_adjustment(df)
    adjb.to_csv(OUT / "metareg_baseline_adjusted.csv", index=False)
    print("Slope of each moderator on the same arms, without vs with baseline severity (both adjusted for scale):")
    print(adjb.to_string(index=False))
    print()

    bubble_figure(df, OUT / "metareg_bubble_plots.png")
    sensitivity_forest(sens, OUT / "metareg_sensitivity_forest.png")
    main_figure3(df, OUT / "figure3_metaregression.png")
    figureSX_ols(df, OUT / "figureSX_ols_sensitivity.png")
    print(f"Wrote outputs to {OUT}")


if __name__ == "__main__":
    main()
```
