## Supplementary Code for "Quantifying placebo response on the MADRS scale in MDD monotherapy trials": validate_metaregression.py

```
"""Compare placebo_metaregression.py with the metafor / clubSandwich reference fits
from validate_metaregression.R (run that first). Prints the largest absolute
difference for each tau^2 method / test combination across all model specs."""
import numpy as np
import pandas as pd

import placebo_metaregression as pm

F = {"null": "1", "scale": "hamd17", "all": "year_c + log2_n_c + prop_c + us + weeks_c + hamd17",
     "all2": "log2_n_c + prop_c + us + weeks_c + base_c + unpub + hamd17"}
for mod in ("year_c", "log2_n_c", "prop_c", "us", "weeks_c", "base_c", "unpub"):
    stem = mod.split("_")[0] if mod != "log2_n_c" else "size"
    F[stem] = mod
    F[f"{stem}_scale"] = f"{mod} + hamd17"
    F[f"{stem}_x"] = f"{mod} * hamd17"

ref = pd.read_csv(pm.OUT / "metafor_reference.csv")
py = pd.read_csv(pm.OUT / "metareg_analysis_data.csv")
rows = []
for (spec, method, test), g in ref.groupby(["spec", "method", "test"]):
    m = pm.fit_rma(py, F[spec], method, test, cluster="study_id")
    t = m.coef_table()
    assert list(t.term) == list(g.term.str.replace("intrcpt", "Intercept")), spec
    rows.append({"spec": spec, "method": method, "test": test,
                 "b": np.abs(t.b.values - g.b.values).max(),
                 "se": np.abs(t.se.values - g.se.values).max(),
                 "p": np.abs(t.p.values - g.p.values).max() if test != "robust" else np.nan,
                 "tau2": abs(m.tau2 - g.tau2.iloc[0]), "QE": abs(m.QE - g.QE.iloc[0]),
                 "k_equal": m.k == g.k.iloc[0]})
r = pd.DataFrame(rows)
pd.set_option("display.width", 200, "display.float_format", "{:.1e}".format)
print(r.groupby(["method", "test"])[["b", "se", "p", "tau2", "QE"]].max())
print(f"\n{len(r)} spec x method x test combinations; {ref.shape[0]} coefficients; "
      f"k identical in all: {r.k_equal.all()}")
print("(robust p omitted: python uses t(m-p), clubSandwich reports Satterthwaite df)")
```
