## Supplementary Code for "Quantifying placebo response on the MADRS scale in MDD monotherapy trials": validate_metaregression.R

```
## Reference fits for validating placebo_metaregression.py.
## Reads the analysis dataset exported by the Python script, fits the same models
## with metafor (and clubSandwich for cluster-robust SEs), and writes
## ../metaregression_output/metafor_reference.csv. Compare with validate_metaregression.py.
## Also checks that the Python dataset reproduces madrs_all from placebo_associations.R.
suppressMessages({library(tidyverse); library(metafor); library(clubSandwich)})
this_dir = tryCatch(dirname(sys.frame(1)$ofile), error = function(e) getwd())
setwd(this_dir)
out_dir = "../metaregression_output"

## --- 1. same arm-level data as placebo_associations.R (lines 5-32)?
dat_clean = read_csv("../supplementary_data/TableS2_ciprianiDataCleaned.csv", show_col_types = FALSE)
older = dat_clean %>% filter(drug_label == "placebo") %>%
  select(study_id, year_published, us, no_randomised, madrs_cfb, scale, prop_plac)
recent = read_tsv("../supplementary_data/TableS4_CTgovDataClean.tsv", show_col_types = FALSE) %>%
  filter(measuretype_derived == "MADRS") %>%
  select(study_id = nct_id, year_published = yearcompleted, no_randomised = armpatientcount,
         madrs_cfb = mean_lsm_or_arithmetic, us, scale = measuretype_derived, prop_plac)
madrs_all = bind_rows(older, recent)
py = read_csv(file.path(out_dir, "metareg_analysis_data.csv"), show_col_types = FALSE)
stopifnot(nrow(madrs_all) == nrow(py),
          max(abs(madrs_all$madrs_cfb - py$y)) < 1e-10,
          all(madrs_all$no_randomised == py$n),
          all(is.na(madrs_all$year_published) == is.na(py$year)),
          all((madrs_all$us == "US") == (py$us == 1)),
          max(abs(madrs_all$prop_plac - py$prop_plac)) < 1e-10)
cat("dataset matches placebo_associations.R madrs_all:", nrow(py), "arms\n")

## --- 2. metafor reference fits
specs = list(null = "~1", scale = "~hamd17",
             year = "~year_c", year_scale = "~year_c+hamd17", year_x = "~year_c*hamd17",
             size = "~log2_n_c", size_scale = "~log2_n_c+hamd17", size_x = "~log2_n_c*hamd17",
             prop = "~prop_c", prop_scale = "~prop_c+hamd17", prop_x = "~prop_c*hamd17",
             us = "~us", us_scale = "~us+hamd17", us_x = "~us*hamd17",
             weeks = "~weeks_c", weeks_scale = "~weeks_c+hamd17", weeks_x = "~weeks_c*hamd17",
             base = "~base_c", base_scale = "~base_c+hamd17", base_x = "~base_c*hamd17",
             unpub = "~unpub", unpub_scale = "~unpub+hamd17", unpub_x = "~unpub*hamd17",
             all = "~year_c+log2_n_c+prop_c+us+weeks_c+hamd17",
             all2 = "~log2_n_c+prop_c+us+weeks_c+base_c+unpub+hamd17")
res = list()
for (nm in names(specs)) {
  f = as.formula(specs[[nm]])
  d = py[complete.cases(model.frame(f, py, na.action = na.pass)), ]   # complete cases
  add = function(r, method, test, se, p)
    res[[length(res) + 1]] <<- data.frame(spec = nm, method = method, test = test,
        term = rownames(r$beta), b = as.numeric(r$beta), se = se, p = p,
        tau2 = r$tau2, QE = r$QE, k = r$k)
  for (mt in c("REML", "DL", "FE")) for (ts in c("knha", "z")) {
    if (mt == "FE" && ts == "z") next
    r = rma(y, vi, mods = f, data = d, method = mt, test = ts)
    add(r, mt, ts, r$se, r$pval)
  }
  r = rma(y, vi, mods = f, data = d, method = "REML", test = "z")
  cr = coef_test(r, vcov = "CR1", cluster = d$study_id)
  add(r, "REML", "robust", cr$SE, cr$p_Satt)
}
write_csv(bind_rows(res), file.path(out_dir, "metafor_reference.csv"))
cat("wrote", file.path(out_dir, "metafor_reference.csv"), "\n")
```
